# Development of the Preterm Behavioral Phenotype Across Childhood

**DOI:** 10.64898/2026.11.30.26369307

**Authors:** Berenice Anaya, Rachel E. Lean, Lisa Gorham, Emily D. Gerstein, Kayle Cohen, Christopher D. Smyser, Cynthia E. Rogers

## Abstract

**Background:** Children born very preterm (VPT) are at increased risk of internalizing, inattention/hyperactivity, and social-communication interaction problems compared to their full-term born (FT) peers. This constellation of problems is known as the Preterm Behavioral Phenotype (PBP). While the PBP has been examined cross-sectionally in preschool, school-age, and adolescent VPT individuals, no study has examined the developmental trajectories of the PBP. Furthermore, the early childhood risk and resilience factors that underlie the emergence and subsequent development of the PBP remain unclear.

**Methods:** Drawing data from a prospective longitudinal study, 171 VPT (born <30 weeks gestation) and 106 FT children completed neurodevelopmental follow-up assessments at ages 2, 5, and/or 9-10 years. At each age, reliable and valid parent-report measures of internalizing, inattention/hyperactivity, and social-communication interaction problems were obtained and analyzed using longitudinal confirmatory factor analysis with multiple imputation for missing data to generate latent PBP factor scores. Early childhood risk and resilience measures of interest from the 2-year follow-up included Bayley-III neurodevelopmental outcomes, parent perceived burden of the child on the family, child stressful/traumatic life events, social disadvantage, maternal psychosocial stress, family dysfunction, and observed quality of the parent-child relationship. Risk and resilience measures were related to PBP trajectories using conditional mixed-effects growth models and multivariable models with cross-validated permutation feature importance testing.

**Results:** At the group-level, VPT children had higher PBP symptoms across all waves compared to FT children (*p* <.007). Further, mean PBP scores were stable for the VPT group (*p* >.87) whereas PBP scores decreased for FT children from age 2 to 5 years (*p* = .04). Visit-to-visit Pearson correlations suggested strong rank order stability between individuals both within the VPT group (*r* range .73 -.98, *p* <.001) and within the FT group (*r* range .71 - .92, *p* <.001). At the individual level, VPT children showed intra-individual stability in PBP symptoms over time while FT children showed decreasing PPB symptoms to age 9-10 years (*p* = .04). Key risk factors that were independently associated with higher initial PBP symptoms in multivariable models included exposure to increased maternal psychosocial distress (ΔRMSE_Int_ = 0.031), poorer Bayley-III cognitive development (ΔRMSE_Int_ = 0.023), and greater neighborhood disadvantage (ΔRMSE_Int_ = 0.026). While these factors were each associated with worsening PBP trajectories in unadjusted growth models (all *p* < .02), none of these risk factors were independently associated with PBP trajectories in multivariable models.

**Conclusions:** Compared to FT children, VPT children showed high and stable PBP symptoms from late infancy to middle childhood, both at the group- and individual-level. These findings suggest that VPT children are at risk of early and persisting socioemotional problems that may require timely preventative intervention and ongoing socioemotional support. Preventative intervention efforts seeking to mitigate the emergence of the PBP in the first years of life could be enhanced by including components that support early infant cognitive development as well as screen for and provide psychosocial support to mothers of VPT infants as early as the NICU stay. Higher-level policies that invest in under-resourced neighborhoods may also promote healthy socioemotional development beginning from early childhood.

## INTRODUCTION

In the United States, approximately 16% of children and adolescents have a psychiatric disorder.^1^ Very preterm birth (VPT, born <32 weeks gestational age [GA]) is one of the strongest risk factors for socioemotional and mental health problems in childhood and adolescence.^2–4^ During the third trimester, preterm birth disrupts structural and functional brain development in key socio-emotional circuits involving the amygdala, hippocampus, and prefrontal cortex.^5,6^ Preterm infants admitted to the Neonatal Intensive Care Unit (NICU) also experience early stress from off-time handling and repeated painful procedures as part of clinical care.^7,8^ Consequently, short-term follow-up studies of VPT infants and young children have consistently shown that socioemotional problems appear early in the risk trajectory, reporting higher levels of dysregulation and behavioral inhibition compared to full term (FT) infants.^9^ These early socioemotional problems, in turn, place VPT children at increased risk of psychiatric disorders later in adolescence.^10^ Specifically, recent estimates suggest that VPT children are three-to-six times more likely than FT children to have a psychiatric disorder^2,11^ and this increased rate has remained stable over the last decade.^3^

More recently, there has been a growing recognition that VPT birth is associated with a distinct triad of socioemotional and behavioral problems in childhood, spanning internalizing symptoms, Attention Deficit/Hyperactivity (ADHD) symptoms, and social-communication interaction problems.^2,12,13^ This comorbid set of symptoms is known as the Preterm Behavioral Phenotype (PBP).^14^ Approximately 20 to 25% of preterm children show elevated symptomology consistent with the PBP.^15,16^ By comparison, less than 10% of preterm children experience broad or general psychopathology,^16^ suggesting that the PBP is the predominant form of socioemotional impairment in VPT children. However, the developmental progression of the PBP remains understudied. Fitzallen et al.^15^ is the only study that has examined the PBP in multiple age groups. Fitzallen et al. included ∼2,500 preterm (<37 weeks GA) children and adolescents aged 3 to 18 years and found that the PBP was more pronounced in school-age children and adolescents than in preschool children, and that infants born at lower GA had greater risk of developing the PBP. However, to date, no study has examined the intra-individual development of the PBP across childhood. Most of the extant literature describing the nature and extent of the PBP has been cross-sectional, documenting elevated PBP symptoms at school-age and adolesence.^14^ Therefore, the degree to which VPT children show individual differences in the emergence and stability of the PBP across childhood remains unclear.

Recently, long-term follow-up studies have begun to delineate inter- and intra-individual variability in the socioemotional trajectories of VPT children using longitudinal multi-level or latent growth curve modelling. This approach provides important insights on how socioemotional problems change over time and the degree to which the individual’s trajectory deviates from the group average. For example, latent growth curve findings from Camerota et al.^17^ indicated that the average trajectory of attention problems in VPT children was low and stable from age 2 to 5 years, but that there was significant individual variability in the initial levels as well as changes in inattention over time. Significant individual variability has also emerged for internalizing and externalizing problem trajectories in two samples of preterm and VPT/very low birthweight children followed from preschool-age to early adulthood.^18,19^ Of particular concern are the high rates of worsening trajectories, with nearly a quarter of preterm children demonstrating increasing internalizing problems^19^ and nearly three-quarters showing increasing social-communication interaction problems^20^ into adolescence^20^ and adulthood.^19^ While these prior studies have examined trajectories of the individual domains of the PBP and highlight worsening symptoms across development, no study has investigated trajectories of the PBP despite its high prevalence.^15,16^

Adding to the paucity of research on the PBP, little is known regarding the risk and resilience factors that underlie individual differences in the PBP. Given that the PBP has been observed in VPT children and extremely preterm children (EPT, <27 weeks GA) without major neurological abnormalities or neurodevelopmental disabilities,^21,22^ proximal and distal socioenvironmental factors likely play an important role. Our prior work has linked multiple socioenvironmental exposures with socioemotional outcomes in early and middle childhood. Specifically, VPT children exposed to higher levels of maternal psychosocial distress factors, including depression and stress, had worse internalizing and externalizing problems at ages 5^23–25^ and 9-10 years.^26^ Broad socioeconomic hardship including family and neighborhood factors, as well as stressful/traumatic life events directly experienced by the child, have also been identified as key risk factors associated with ADHD and internalizing problem outcomes.^23,24,27^ While these risk factors have not been examined in relation to PBP trajectories, other longitudinal studies have examined socioeconomic hardship in relation to socioemotional and attention trajectories, with mixed results.^17–19^ For example, lower socioeconomic status (SES) and strained household circumstances have been associated with worsening internalizing^19,28^ and externalizing^28^ trajectories in VPT individuals across childhood^28^ and into adulthood.^19^ Conversely, other studies have found no effect of SES on internalizing, externalizing, or inattention trajectories.^17,18^ However, Scott et al.^18^ included a predominantly White (71%) and middle-upper SES (69%) cohort of preterm children, highlighting the importance of including socially diverse samples in order to detect the effects of SES.^29^ Independent of lower SES, exposure to maternal depression has also been related to higher internalizing and externalizing problem trajectories in preterm children followed to age 6 years.^28^ Protective factors have received less attention. At least one study suggests that the quality of the parent-child relationship may promote resilient socioemotional trajectories, such that fewer attachment and parent-child relationship problems have been associated with declining internalizing trajectories in VPT children from school-age to early adulthood.^19^

### The current study

A large and compelling body of literature has established that VPT birth is associated with socioemotional problems beginning in early childhood and persisting into adolescence,^9,11^ along with mounting evidence that the PBP is the most common form of socioemotional impairment in this group.^15,16^ However, individual differences in the development of the PBP, as well as the risk and resilience factors that may underlie variability in PBP trajectories, have not been investigated.^14^ Study findings may inform the timing of risk periods for the emergence and severity of the PBP and identify VPT children at risk of elevated or worsening PBP trajectories. Furthermore, elucidating the early childhood risk and resilience factors at the individual, proximal, and distal levels that underlie the emergence and persistence of PBP problems is critical for identifying modifiable exposures to target in early interventions. Therefore, the current study sought to describe the development of the PBP in VPT children at ages 2, 5, and 9-10 years and identify the early childhood risk and resilience factors associated with the emergence and stability of PBP trajectories. We hypothesized that compared to FT children, VPT children would show worse PBP problems across development, characterized by strong between-individual stability across visits as well as high-stable or increasing individual PBP trajectories over time. We also hypothesized that early childhood socioenvironmental risk factors would be associated with worse PBP trajectories (high-stable or increasing) whereas resilience factors would be associated with improving (decreasing) or optimal (low-stable) trajectories.

## METHODS

The current study includes 277 children participating in a prospective longitudinal study investigating the neurodevelopmental and psychiatric outcomes of VPT children at Washington University School of Medicine (see Table 1 for sample characteristics). Excluding VPT participants who were deceased (*n* = 24) or withdrawn (*n* = 17), 171 infants born VPT (≤ 30 weeks GA) were recruited from the St. Louis Children’s Hospital Level-III neonatal intensive care unit (NICU) and followed-up at ages 2 (*n =* 133), 5 (*n =* 126), and 9-10 years (*n =* 117). A group of FT control children (*n* = 106) were recruited via two mechanisms; 73 FT children were identified as infants from a contemporaneous study at an adjoining obstetric service and 33 FT control children were recruited from the local community at age 5 years.^30^ Exclusion criteria for all participants included parent unable to give informed consent, infant chromosomal/congenital abnormality, and suspected/proven congenital infection. Additional exclusion criteria for the FT group included maternal prenatal positive urine drug screen, neonatal acidosis (pH <7.20) on umbilical cord or arterial blood gas in the hour of life, and clinically significant brain abnormality.

**Table 1.** Sample Characteristics (N = 277)

| **Variable, m (SD)** | **VPT<br>(*N* = 171)** | **FT<br>(*N* = 106)** | ***p*** |
|---|---|---|---|
| Gestational Age (weeks) | 26.00 (1.80) | 39.12 (1.07) | .001 |
| Child Sex at Birth, N (%) |  |  | .34 |
| *Female* | 79 (46.2) | 56 (52.8) |  |
| *Male* | 92 (53.8) | 50 (47.2) |  |
| Child Race, *N* (%) |  |  | .005 |
| *Black* | 81 (47.4) | 71 (67) |  |
| *White* | 81 (47.4) | 34 (32.1) |  |
| *Asian* | 5 (2.9) | 0 (0.0) |  |
| *Biracial* | 4(2.3) | 1 (0.9) |  |
| Maternal Race *N,* (%) |  |  | .001 |
| *Black* | 80 (46.8) | 71 (69.6) |  |
| *White* | 91 (53.2) | 35 (30.4) |  |
| Maternal Age at Birth (Years) | 27.93 (7.13) | 26.83 (6.12) | .63 |
| Child Age Visit 2 | 2.40 (0.30) | 2.40 (0.17) | .67 |
| Child Age Visit 5 | 5.64 (0.44) | 5.82 (0.59) | .01 |
| Child Age Visit 9-10 | 9.94 (0.61) | 9.91 (0.65) | .87 |
| PBP Latent Factors |  |  |  |
| *PBP Age 2* | 0.05 (0.26) | -0.09 (0.23) | .02 |
| *PBP Age 5* | 0.11 (0.68) | -0.19 (0.61) | .001 |
| *PBP Age 9-10* | 0.10 (0.61) | -0.16 (0.55) | .001 |
| Early Risk and Resilience Factors |  |  |  |
| *Bayley-III Cognition* | 82.26 (12.33) | 90.16 (11.82) | .001 |
| *Bayley-III Language* | 85.28 (14.17) | 96.11 (17.33) | .001 |
| *Bayley-III Motor* | 79.27 (14.55) | 96.27 (17.66) | .001 |
| *Child Impact on Family* | 27.03 (8.01) | 28.02 (7.80) | .67 |
| *Maternal Psychosocial Stress Index* | 1.13 (1.09) | 1.14 (1.15) | .98 |
| *Maternal Sociodemographic Stress Index* | 1.69 (1.34) | 1.98 (1.44) | .24 |
| *Family Dysfunction* | 1.51 (0.41) | 1.66 (0.43) | .16 |
| *PCI Dyadic Conflict* | 1.73 (1.07) | 1.72 (1.00) | .86 |
| *PCI Intrusiveness* | 1.88 (1.01) | 1.69 (0.91) | .27 |
| *PCI Sensitivity* | 3.76 (1.15) | 4.01 (1.07) | .11 |
| *PCI Dyadic Pleasure* | 3.08 (1.29) | 3.14 (1.29) | .80 |
| *Birth Area Deprivation Index* | 67.04 (22.95) | 62.61 (25.64) | .07 |
| *Social Support Satisfaction* | 5.35 (1.08) | 5.04 (1.21) | .20 |
| *Child Stressful/Traumatic Events* | 2.32 (2.27) | 1.59 (1.75) | .10 |

*Note*: Pooled averages across all imputed datasets (*n* = 40).

### Procedures

At corrected-age 2 years (*n* = 161) and chronological ages 5 (*n* = 194) and 9-10 (*n* = 191) years, VPT and FT children completed a comprehensive developmental evaluation conducted at Washington University School of Medicine. At each follow-up visit, parent-report measures of children’s socioemotional capabilities and challenges were collected to assess the PBP. The current study also included a range of early childhood measures that were obtained from the 2-year follow-up to examine risk and resilience factors that potentially relate to the emergence and subsequent development of the PBP. Key measures were obtained from a direct neurodevelopmental assessment, semi-structured parent-child interaction (PCI) observations, and parent-report questionnaires of the child’s life circumstances and experiences. Primary caregivers provided informed written consent at each visit and children provided verbal assent at age 9-10 years. All study procedures were approved in accordance with the Declaration of Helsinki by the Washington University Institutional Review Board.

### Measures

#### The Preterm Behavioral Phenotype (BPB)

In keeping with our prior work,^31,32^ measures of internalizing symptoms, ADHD symptoms, and social communication-interaction problems were obtained from reliable and valid parent-report questionnaires (summarized in Table S1, descriptives provided in Table S2, Supplementary Material) Briefly, measures at the 2-year timepoint included the Infant Toddler Socioemotional Assessment^33^ (ITSEA; internalizing scale, activity/impulsivity subscale, social competency scale [the competency scale includes an inattention subscale]) and the Modified Checklist for Autism in Toddlers^34^ (MCHAT; total number of items failed). Measures at the 5-year timepoint included the Child Behavior Checklist^35^ (CBCL; internalizing scale), Conners’ Parent Rating Scale-Revised^36^ (CPRS-R; ADHD index), and the Social Responsiveness Scale-2^37^ (SRS-2; total). Similarly, at the 9-10 timepoint, measures included the Child Behavior Checklist^35^ (CBCL; internalizing scale), Screen for Child Anxiety Related Disorders^38^ (SCARED; total), Conners’ 3^rd^ Edition^39^ (Conners’ 3; hyperactivity/impulsivity index, inattention index), and the Social Responsiveness Scale-2^37^ (SRS-2; total). Collectively, these measures have good psychometric properties and have been used extensively in clinical and research settings.^40–44^

#### Risk and Resilience Factors at Age 2 Years

##### Child-centered factors

###### Neurodevelopment

Cognitive, language, and motor development was assessed using the Bayley Scales of Infant and Toddler Development (Bayley-III)^45^ at corrected-age 2 years. The Bayley-III has good test-retest reliability,^45^ predictive validity for neurodevelopmental outcomes,^46,47^ and has been used in multiple follow-up studies of preterm children, including the current study cohort.^48–50^ The Bayley-III provides age-normed standardized composite scores (m=100, SD=15) for each domain, with higher scores indicating better developmental outcome.

###### Impact on Family

The Impact on Family Scale-General Version (IoF-G)^51^ measures parent perceptions of the extent that the child places strain or burden on family life, including financial impact, disruption of family planning, caretaker burden, and social/family impact. The original IoF was designed for use in children with chronic illness.^52^ The general version does not refer to the child as having an illness and has been used to describe the impact of raising a VPT child on family outcomes.^53^ Total IoF-G scores were used, with higher scores suggesting greater perceived negative impact on family life.

##### Proximal and distal socio-environmental risk factors

###### Social disadvantage

To describe the socioeconomic and life circumstances that have the potential to increase stress for the child’s primary caregiver, a cumulative maternal demographic stressor index^48^ was used using five factors that were dichotomized (present = 1, absent = 0) and summed (0–5): young mother at delivery (age ≤ 18 years), racial minority population (self-reported Black or African American, to account for social and health inequities resulting from structural racism), no High School degree, public health insurance at delivery, and single parent household.^54–56^ To assess the border socioecological context, national Area Deprivation Index (ADI) percentiles were obtained using household zip-codes.^57^ The ADI measures neighborhood disparities in rates of poverty, housing quality, and access to basic necessities using geocoded Census block-level data. Higher ADI percentiles indicate greater neighborhood socioeconomic disadvantage.

###### Maternal Psychosocial Stress

A cumulative maternal psychosocial distress Index^27^ was used to account for cumulative exposure to overlapping aspects of maternal distress. The index (range 0 – 4) was created by summing four dichotomized risk measures (1 = score above the standard clinical cut-off or in the poorest tertile of the study sample, 0 = score in the normal range): depressive symptoms (Beck Depression Inventory-II total score >13^58^), anxiety symptoms (Hospital Anxiety and Depression Scale, anxiety scale score >10^59,60^), poor social support (Social Support Questionnaire^61^ satisfaction scale score ≤5.30), and parenting stress (Parent Stress Index Short Form [PSI-SF] total stress score ≥ 85^th^ percentile).^62^

###### Family Dysfunction

The Family Assessment Device (FAD) assesses family dysfunction across affective responsiveness, affective involvement, behavior control, communication, problem solving, and family role domains.^63^ The general functioning scale was selected for the current study because it provides an overall measure of pathology in the family system, is highly inter-correlated with the other FAD scales,^64^ and has the strongest internal reliability of the FAD scales.^65^

###### Parent intrusiveness and parent-child conflict

At the 2 year-follow-up, children and their primary caregiver participated in a semi-structured PCI observation. Dyads completed a peg board puzzle, shape sorter, and read books together if time permitted. PCIs were video-taped and coded using the Parent-Child Interaction Rating Scale (PCIRS).^66^ The PCIRS is a validated observational scheme similar to scales from the Early Child Care Research Network^67^ and has been used in typically-developing children and VPT children.^68,69^ Ratings for the total observation period were made using a Likert scale (1 – 5), where higher ratings indicate greater intensity and frequency of the behavior observed. A quarter of video tapes were co-coded by all raters (blind to participant birth-group and study hypotheses) for reliability. Parent intrusiveness measured the extent that the parent demonstrated adult-centered, overstimulating, and controlling behaviors (Inter-rater Correlation Coefficient [ICC] = .82). Parent-child conflict was defined as vented tension or hostility in the dyad, evidenced by very minimally or not responding to a bid for attention, curt or negative responses, or tense silence (ICC = .90).

###### Stressful/traumatic life events

Stressful/traumatic life events experienced by the child from birth to age 2 years were assessed using the parent-report Child Life Events Scale (CLES).^70^ The CLES asks about the occurrence of normative stressful events (*e.g.,* new baby sibling) to traumatic events (*e.g*., witnessed someone use a weapon). The total number of events was used. This measure has been used in the current study cohort and related to socioemotional outcomes at age 5 years.^27^

##### Proximal socio-environmental protective factors

*Parent sensitivity and parent-child pleasure.* The current study also included two positively-oriented scales from the PCRIS^66^ as protective factors that may enhance resilient outcomes.^19^ Parent sensitivity measures parenting behaviors that are child-centered, well-timed, and meet the emotional and behavioral needs of the child (ICC = .91). Parent-child pleasure reflects mutual enthusiasm, joyfulness, and positive conversation or tone between the dyad (ICC = .79).

#### Prematurity-related Risk Factors

Infant clinical information was prospectively collected from the medical record during the NICU stay. The infant clinical risk index (range 0–10) represented the sum of ten clinical morbidities (present = 1, absent = 0): intrauterine growth restriction, oxygen supplementation at 36 weeks, did not receive antenatal steroids, received postnatal dexamethasone, necrotizing enterocolitis, confirmed sepsis, patent ductus arteriosus, retinopathy of prematurity, ≥3 standard deviation decrease in weight-for-height/length by term-equivalent age, and >75th percentile for total parenteral nutrition.^32,48^ High-grade perinatal white matter injury (WMI) included grade III/IV intraventricular hemorrhage, post-hemorrhagic hydrocephalus, and cystic periventricular leukomalacia observed on term-equivalent structural MRI scans and cranial ultrasound (see our previous publications for details^32,71,72^). Maternal stress in the NICU was assessed with the Parental Role Alteration subscale of the Parental Stressor Scale (PSS).^73^ This subscale captures the emotional stress of having an infant admitted to the NICU, including stressors such as parent-infant separation and being unable to care for and protect their infant from painful procedures. The PSS has been used in studies of mothers of VPT infants, including the current study cohort.^25,74^

### Data Analysis Plan

Data cleaning and analysis were conducted in R software (4.5.3, R Core Team). Longitudinal Confirmatory Factor Analysis (LCFA) was used to estimate the latent structure of the PBP at the 2-, 5-, and 9/10-year follow-up visits. Models were specified using the *lavaan* package along with the *mice* package for multiple imputation of missing data. The initial configural model fit the data well (CFI: 813; RMSEA: .172; SRMR: .092). There was also evidence of strong measurement invariance, such that the metric (*F*(4, 323.1) = 1.946, *p* = .10) and scalar (*F*(8, 1100.7) = 1.491, *p* = .16) measurement invariance models did not worsen model fit (full details in Supplement). Estimated PBP factor scores (see Table 1) were extracted from the metric model, which retains variability in PBP scores over time, for use in subsequent analysis.

First, development of the PBP was investigated by examining the mean structure, rank-order stability, and individual trajectories of PBP factor scores. Specifically, mean structure was estimated in a multilevel modeling framework using the *lmer* and *emmeans* packages. PBP factor scores were modeled as a function of study visit (3-level factor), birth group (coded FT = 0, VPT = 1), and their interaction. Next, between-individual rank-order stability was evaluated using visit-to-visit Pearson correlations of PBP factor scores, for VPT and FT children separately. Individual trajectories were then examined using a linear mixed-effects growth model. PBP scores were modeled as a function of child age at follow-up as a continuous random effect, birth group as a fixed effect, and the interaction between age and birth group. Family membership was included as a cluster variable to account for VPT multiple births. Given our prior work establishing strong links between social disadvantage and adverse outcomes,^30,48,75,76^ growth models were adjusted for the social-demographic stressor index.

Second, risk and resilience factors were each fitted to separate conditional growth models to test their effect on PBP symptoms over time. Significant factors were then fitted in a multivariate model that used subject-level, cross-validated block permutation testing to evaluate the relative predictive utility of each factor accounting for the other factors (significance based upon 95% CIs, with the lower CI > 0). Within each fold (*n* = 5), the model was fitted to a training set (80% of sample, ∼ 223 participants) and then evaluated on an unseen validation block (20% of sample, ∼ 56 participants) to establish a baseline out-of-sample prediction error (RMSE between the PBP scores and fixed-effects population predictions). To isolate the predictive value of each factor, the subject-level vector of each factor was randomly shuffled across participants within the validation (50/fold). Out-of-sample prediction error was recalculated for each permutation, and the importance of each factor was defined as the mean increase in validation RMSE. Scores were aggregated across all five folds to compute overall mean importance, SE, and 95% Confidence Intervals (CIs). Permutation testing first examined the importance of the main effect of each factor (e.g., association between cognitive development and the PBP intercept) followed by an interaction term with age (e.g., association between cognitive development and PBP trajectories).

#### Prematurity-related factors

Within the VPT group, infant clinical risk index, high-grade white matter injury (coded none/mild = 0, high-grade = 1), and NICU stress associated with parental role alteration were examined in relation to PBP trajectories. Subject-level, cross-validated block permutation testing was repeated, evaluating the predictive utility of prematurity-related risk factors in addition to risk and resilience factors identified in the whole-cohort analyses.

## RESULTS

### Development of the PBP

Mixed-effects models of mean-level change in PBP symptoms indicated a significant main effect of birth group (*F*(1, 234) = 23.986, *p =* .006) and a follow-up visit by birth group interaction (*F*(2, 560) = 5.183, *p =* .006). Post-hoc contrasts for each follow-up visit further suggested that mean PBP factor scores were higher in VPT children compared to FT children across all waves (all *p* < .007, see also Table 1). While there were no significant visit-to-visit changes in mean PBP scores in the VPT group (*p >* .87), but there was a significant decrease in mean PBP scores from the 2-year to the 5-year visit in the FT group (*t*(221) = 2.449, *p* = .04).

Regarding between-individual differences over time, there was high rank-order stability between individuals with strong visit-to-visit correlations of PBP symptoms in both the VPT group (Pearson *r* range *=* .73 to .89, *p* <.001) and the FT group (Pearson *r* range *=* .71 to .92, *p* <.001) (Figure 1). Results from the growth model examining within-individual trajectories of the PBP were highly consistent with group-level findings, such that individual trajectories of PBP symptoms differed as a function of birth group over time (γ_40_ = 0.014, *SE* = 0.007, *p* = .04). More specifically, VPT children exhibited stable PBP trajectories at the individual level, whereas FT children showed decreasing PBP trajectories from age 2 to 9/10 years (Figure 2).

**Figure 1.**
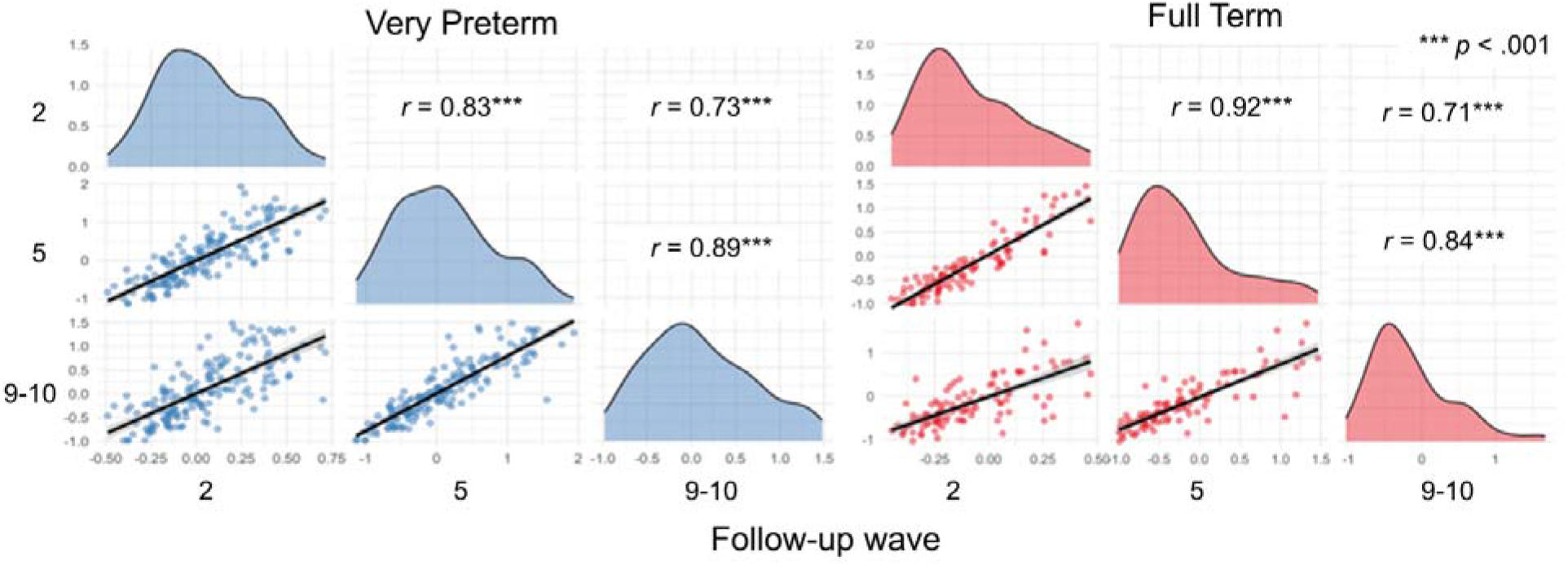
Rank-order stability of latent Preterm Behavioral Phenotype (PBP) factor scores in very preterm (blue) and full term children (red) at ages 2, 5, and 9-10 years.

**Figure 2.**
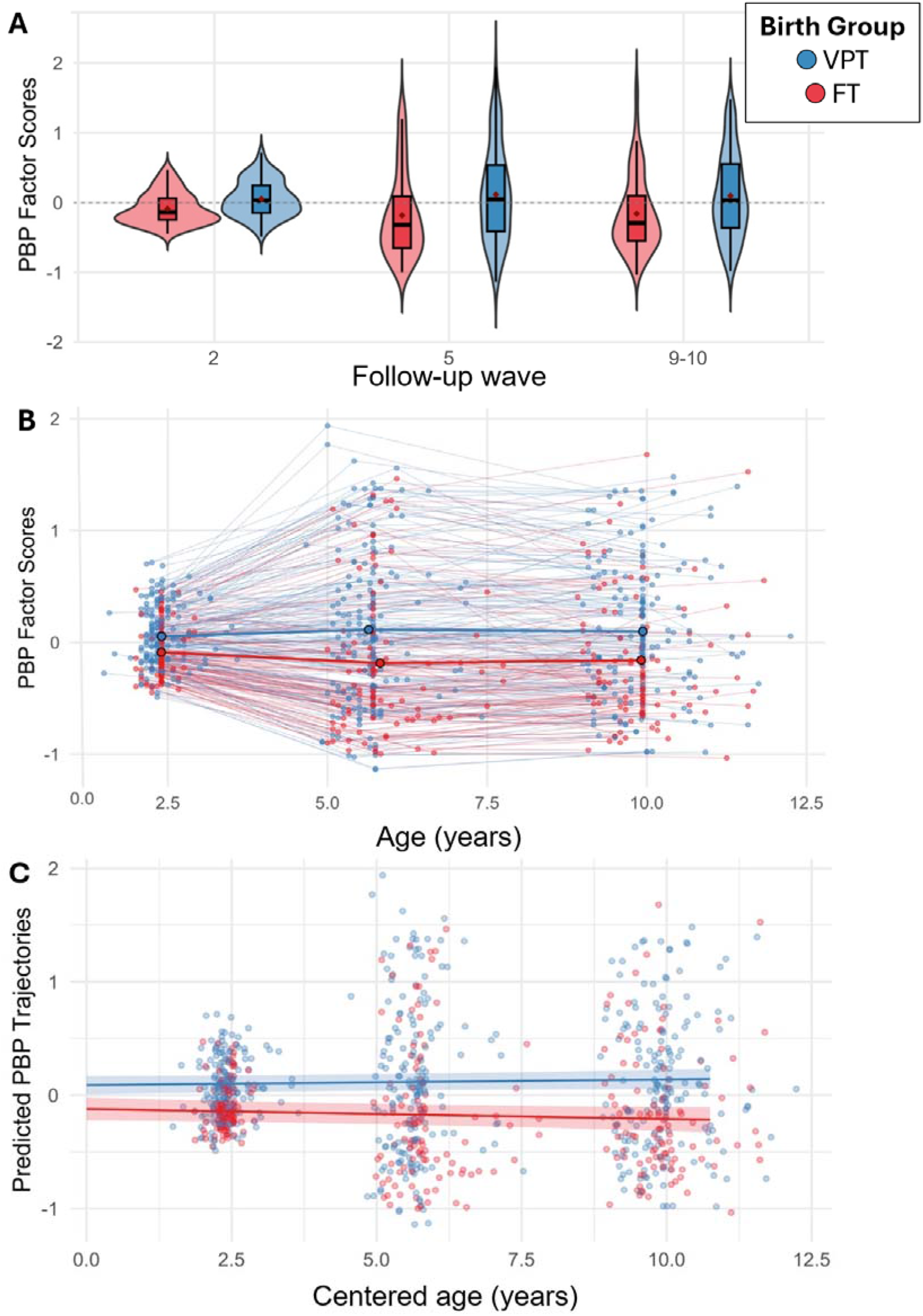
Group mean changes in Preterm Behavioral Phenotype (PBP) factor scores over time for very preterm (VPT) and full-term (FT) children **(Panel A)**. Diamonds reflect group means; dashed lines reflect sample grand mean. Raw **(Panel B)** and model-predicted (pooled) PBP growth trajectories by birth group **(Panel C)**.

### Early Childhood Risk and Resilience Factors Associated with PBP Trajectories

The results from the separate unadjusted conditional growth models examining each risk and resilience factor at age 2 in relation to PBP trajectories are shown in Table 2. Regarding child-centered factors, poorer Bayley-III cognitive, motor, and language development were related to higher PBP symptoms at age 2 years (all *p* < .002) for both VPT and FT children. Furthermore, poorer Bayley-III cognitive development (*p =* .03), as well as greater parent-rated burden of the child on the family (*p* = .01), were associated with increasing PBP trajectories for both birth groups. In terms of socio-environmental risk factors, exposure to greater maternal socio-demographic index stressors (*p* = .001) and child stressful/traumatic life events (*p* = .001) were associated higher initial PBP symptoms at age 2 years for both VPT and FT children. A different set of socio-environmental risk factors were associated with increasing or worsening PBP trajectories for both VPT and FT children, including exposure to higher levels of maternal psychosocial distress (*p* = .002), family disfunction (*p* = .005), and ADI percentiles (*p* = .02). These significant factors were carried forward for inclusion in subsequent multivariable feature importance testing. In contrast, PCI ratings were not significant (*p* > .05).

**Table 2.** Conditional Growth Models of Risk and Resilience Factors in Relation to PBP Trajectories (N = 277).

| **Model** | **Parameter Estimate** | **Estimate** | **SE** | ***p*** | **CI<br>2.5 %** | **CI<br>97.5 %** |
|---|---|---|---|---|---|---|
| Model 1 | Bayley-III Cognition | **-0.011** | **0.002** | **0.000** | **-0.015** | **-0.007** |
| Model 1 | Age x Bayley-III Cognition | **-0.001** | **0.000** | **0.030** | **-0.001** | **-0.000** |
| Model 2 | Bayley-III Motor | **-0.007** | **0.002** | **0.002** | **-0.011** | **-0.002** |
| Model 2 | Age x Bayley-III Motor | -0.000 | 0.000 | 0.096 | -0.001 | 0.000 |
| Model 3 | Bayley-III Language | **-0.008** | **0.002** | **0.000** | **-0.012** | **-0.004** |
| Model 3 | Age x Bayley-III Language | -0.000 | 0.000 | 0.110 | -0.001 | 0.000 |
| Model 4 | Impact on Family | **0.013** | **0.003** | **0.000** | **0.007** | **0.019** |
| Model 4 | Age x Impact on Family | **0.002** | **0.001** | **0.010** | **0.000** | **0.003** |
| Model 5 | Maternal Psychosocial Stress Index | **0.078** | **0.032** | **0.017** | **0.014** | **0.142** |
| Model 5 | Age x Maternal Psychosocial Stress Index | **0.012** | **0.004** | **0.002** | **0.005** | **0.020** |
| Model 6 | Family Dysfunction | 0.102 | 0.081 | 0.208 | -0.057 | 0.260 |
| Model 6 | Age x Family Dysfunction | **0.028** | **0.010** | **0.005** | **0.009** | **0.047** |
| Model 7 | PCI Dyadic Pleasure | -0.001 | 0.048 | 0.981 | -0.095 | 0.093 |
| Model 7 | Age x PCI Dyadic Pleasure | -0.006 | 0.006 | 0.347 | -0.019 | 0.007 |
| Model 8 | PCI Sensitivity | -0.063 | 0.056 | 0.260 | -0.173 | 0.047 |
| Model 8 | Age x PCI Sensitivity | 0.004 | 0.007 | 0.567 | -0.010 | 0.019 |
| Model 9 | PCI Intrusiveness | 0.042 | 0.069 | 0.542 | -0.094 | 0.178 |
| Model 9 | Age x PCI Intrusiveness | -0.003 | 0.009 | 0.781 | -0.021 | 0.016 |
| Model 10 | PCI Dyadic Conflict | 0.030 | 0.036 | 0.403 | -0.040 | 0.100 |
| Model 10 | Age x PCI Dyadic Conflict | -0.004 | 0.006 | 0.509 | -0.015 | 0.008 |
| Model 11 | Maternal Sociodemographic Stress Index | **0.077** | **0.024** | **0.001** | **0.030** | **0.124** |
| Model 11 | Age x Maternal Sociodemographic Stress Index | 0.003 | 0.003 | 0.362 | -0.003 | 0.008 |
| Model 12 | Area Deprivation Index | **0.004** | **0.001** | **0.002** | **0.002** | **0.007** |
| Model 12 | Age x Area Deprivation Index | **0.000** | **0.000** | **0.024** | **0.000** | **0.001** |
| Model 13 | Child Stressful/Traumatic Events | **0.042** | **0.012** | **0.001** | **0.017** | **0.066** |
| Model 13 | Age x Child Stressful/Traumatic Events | 0.000 | 0.002 | 0.893 | -0.004 | 0.004 |

*Note.* CI = confidence intervals. Estimates pooled across 40 imputed datasets. Interactions with Birth Group were tested but were not significant. Significant effects highlighted in bold.

Table 3 summarizes the results of the multivariable cross-validation permutation feature importance testing. The maternal psychosocial distress index yielded the largest overall drop in out-of-sample performance when evaluating associations with the PBP intercept (Δ*RMSE_Int_* = 0.031, *SE* = 0.015), suggesting that this risk factor was uniquely important for predicting initial PBP symptoms at age 2. Bayley-III cognitive development (Δ*RMSE_Int_* = 0.023, *SE* = 0.010) and ADI percentiles (Δ*RMSE_Int_* = 0.026, *SE* = 0.013) also demonstrated independent predictive utility of the PBP at age 2. When evaluating the importance of each predictors’ interaction with age, none of the predictors demonstrated independent utility in explaining PBP symptoms over time.

**Table 3.** Pooled Cross-Validation permutation importance metrics using multiple imputation.

|  | **Parameter** | **Importance (ΔRMSE)** | ***SE*** | **95% CI** |
|---|---|---|---|---|
| Main Effects |  |  |  |  |
|  | Maternal Psychosocial Stress Index | **0.031** | **0.015** | [0.002, 0.060] |
|  | Bayley-III Cognition | **0.029** | **0.010** | [0.009, 0.049] |
|  | Area Deprivation Index | **0.026** | **0.013** | [0.001, 0.050] |
|  | Impact on Family | 0.013 | 0.009 | [-0.005, 0.031] |
|  | Birth Group | 0.008 | 0.005 | [-0.002, 0.018] |
|  | Child Stress/Traumatic Events | 0.006 | 0.005 | [-0.004, 0.015] |
|  | Family Dysfunction | 0.001 | 0.002 | [-0.003, 0.004] |
|  | Sociodemographic Stress Index | -0.001 | 0.003 | [-0.007, 0.006] |
| Slope |  |  |  |  |
|  | Age × Maternal Psychosocial Stress Index | 0.008 | 0.006 | [-0.004, 0.019] |
|  | Age × Area Deprivation Index | 0.003 | 0.003 | [-0.003, 0.010] |
|  | Age × Family Dysfunction | 0.002 | 0.003 | [-0.004, 0.008] |
|  | Age × Impact on Family | 0.001 | 0.003 | [-0.004, 0.007] |
|  | Age × Bayley-III Cognition | 0.001 | 0.002 | [-0.003, 0.006] |
|  | Age × Birth Group | 0.001 | 0.002 | [-0.004, 0.005] |

*Note.* ΔRMSE = mean increase in out-of-sample Root Mean Square Error following subject-level permutation across 5-fold cross-validation, pooled across 40 imputed datasets. SE = pooled standard error; CI = confidence interval across Rubin's rules. Continuous predictors were centered at sample means; age was centered at the global sample minimum.

### Prematurity-Related Risk Factors

Within the VPT group, conditional growth models suggest that high-grade white matter injury was associated with higher initial PBP symptoms at age 2 years (γ_30_ = 0. 124, *SE* = 0.064, *p* = .050). Additionally, PBP trajectories increased as a function of higher infant clinical risk index (γ_40_ = 0.005, *SE* = 0.003, *p* = .049) and parental stress in the NICU (γ_40_ = 0.016, *SE* = 0.007, *p* = .019). When these prematurity-related risk factors were included in a multivariate model, cross-validation permutation feature importance testing indicated that permuting the interaction effect of parental stress in the NICU with age (ΔRMSE = 0.090, SE = 0.018) was the only factor that resulted in an overall decrease in model performance (see Supplementary Table S3 for full results).

## DISCUSSION

Extending our prior cross-sectional work examining PBP outcomes in VPT children at ages 5 and 9-10 years,^31,32^ the current study examined the development of the PBP from ages 2 to 9-10 years and investigated the risk and resilience factors associated with PBP trajectories over time. After covarying for maternal socioeconomic stressors and family clustering, we found that mean-level PBP problems changed over time as a function of birth-group. Specifically, VPT children had worse PBP symptoms than FT children at ages 2, 5, and 9-10 years and there were no visit-to-visit changes in PBP symptoms in the VPT group. In contrast, PBP symptoms appeared to improve for FT children between ages 2 and 5 years, which then remained stable at the group-level to age 9-10 years. These findings suggest a high degree of mean-level stability in PBP risk for VPT children relative to FT children, with PBP symptoms emerging early in late infancy and potentially widening during the transition to school.^77^ Current study findings are somewhat consistent with Fitzallen et al.,^15^ who examined the PBP in a preterm cohort born <37 weeks GA and found that PBP symptoms were more pronounced during childhood and adolescence compared to the pre-school period. Our findings highlight sustained risk in the PBP that emerges as early as age 2 years among VPT children, who are at greater risk of psychopathology due to younger GA.^12,78^

This is the first study to chart the development of the PBP at the individual-level from infancy to middle childhood, examining both between-person differences in rank-order stability as well as trajectories of the PBP within individuals. Importantly, we found strong visit-to-visit correlations in PBP symptoms, suggesting that VPT children and FT children maintained their relative position in the distribution of PBP symptoms within their respective birth-group at each follow-up visit. Although between-individual differences were similar for both groups, there was also evidence that intra-individual trajectories of the PBP differed for VPT and FT children. Specifically, VPT children demonstrated stable PBP trajectories whereas FT children showed decreasing symptom trajectories over time. These within-individual findings are consistent with group-level findings, together suggesting that the co-occurrence of internalizing, inattention, and social communication-interaction problems is characterized by stability and continuity of symptoms over time in VPT children, but stability and discontinuity in FT children. Stability and continuity of the PBP in VPT children partially align with prior studies of broad internalizing/externalizing and attention trajectories showing stable patterns for VPT groups across similar age ranges.^17–19^ It should be noted that these prior studies report substantial within-person variability, whereas we found high-rank order stability in both groups, a difference that may be partially attributed to our latent factor approach, which capitalizes on shared covariance among indicators. Additionally, prior studies have examined trajectories of VPT individuals into adulthood^18,19^ whereas our cohort was followed to middle childhood. It is possible that other aspects of psychopathology show different developmental trajectories or that longer observation periods may be needed to detect significant within-individual changes in symptomology. In contrast to VPT children, the decreasing symptom trajectories in FT children potentially reflect the normative peak of negative emotionality during infancy followed by a decrease in behavioral problems and impulsivity as self-regulation, executive functions, and social-competency skills rapidly improve during the preschool- and school-age years.^79–81^ Taking our group- and individual-level PBP findings together, VPT children show elevated and stable PBP symptoms relative to FT children that emerge in late infancy and persist at least into middle childhood. As such, VPT children are a high-risk group in need of early and ongoing socio-emotional supports and interventions that span the infant and school-age years.

We also examined the extent to which risk and resilience factors across child-centered, proximal, and distal domains were associated with PBP trajectories. We found that poorer cognitive, language, and motor development and exposure to greater maternal socio-demographic stressors and stressful/traumatic life events were each associated with higher initial levels of the PBP at age 2 years in unadjusted growth models. These findings are consistent with the known overlap between neurodevelopmental and psychiatric risk^75,82^ as well as the socioenvironmental risk factors that have been frequently implicated in developmental psychopathology.^83,84^ Critically, early childhood risk factors across child-centered, proximal, and distal domains were also associated with the PBP over time in unadjusted models, including poor cognitive development, greater family burden, maternal psychosocial distress, family dysfunction, and neighborhood deprivation at age 2 years. Similar set of risk factors have been linked with worsening internalizing and externalizing problems,^85–87^ with other studies highlighting that exposure in the first years of life may be most impactful when the underlying neurobiological mechanisms of stress responses and socio-emotional functioning are especially sensitive to adversity.^88–90^ Screening for these risk factors in the first years of life may be important for the early identification of VPT infants at increased risk of early and worsening PBP problems in childhood. Prior work also shows that infancy is a sensitive period for the parent-infant bond^91^ and that modifying the parent-child relationship is associated with improved child mental health.^92^ Furthermore, higher-quality parent-infant relationships may improve the internalizing outcomes of VPT children.^19^ However, we found no association between our observed parenting factors and PBP development. Zhou et al. assessed parenting quality in the postpartum period,^19^ whereas we assessed the quality of the parent-child relationship by age 2 years, a time when psychosocial and parenting stress may begin to improve among families of VPT children.^93,94^

Importantly, several of the risk factors that were associated with initial levels and subsequent trajectories of the PBP are likely to co-occur.^95^ As such, the multivariable cross-validation permutation testing aimed to evaluate which of these risk factors were independently and most strongly associated with PBP risk. Maternal psychosocial stress, infant cognitive delays, and neighborhood disadvantage were identified as the key risk factors that were independently associated with the intercepts or initial PBP symptoms at age 2 years. More specifically, maternal psychosocial stress emerged as the strongest predictor, potentially reflecting the heritability of socioemotional problems and challenges in providing a supportive social environment.^96,97^ Independent of maternal psychosocial stress, poorer infant cognitive development and exposure to higher levels of neighborhood deprivation also explained unique variance in the emergence of the PBP at age 2 years. Childhood cognitive-behavioral interventions and investing in under-resourced neighborhoods have been readily identified as effective approaches for supporting child socioemotional development.^98,99^ We note that although maternal psychosocial stress, infant cognition, and neighborhood deprivation were each associated with PBP trajectories in separate unadjusted growth models, the findings of the multivariable feature testing more specifically suggest that these risk factors do not independently explain additional variance in the BPB slope over and above their unique effects on PBP intercepts. Taken together, these collective findings emphasize that addressing maternal psychosocial stress as part of early preventative interventions, as early as the NICU stay, may be most effective in mitigating the emergence of the PBP in early childhood. Early preventative interventions that take a multi-level approach across individual-, family-, and neighborhood-levels may also be important supporting the early socioemotional development of young VPT and FT children. Additionally, within the VPT group, VPT infants with high-grade WMI and greater clinical risk were found to be at greatest risk for the PBP. These findings align with prior work showing that VPT children with higher neurological and medical risk exhibit greater neurodevelopmental and socioemotional problems across early childhood and preschool-age.^100,101^ Together, these findings indicate that VPT with greater perinatal risk may be prioritized for early specialist follow-up care that includes wrap-around services for cognitive and socioemotional development in at-risk clinical populations.

The current study had many notable strengths, including large sample size for a VPT follow-up cohort, prospective longitudinal study design, the inclusion of a FT control group, and comprehensive assessment of the psychosocial environment including family- and neighborhood factors. However, our findings should be interpreted in light of study limitations. First, although our sample size is comparable or larger than previous follow-up studies of VPT children,^18,55^ we may have been underpowered to detect small effect sizes when using advanced longitudinal modeling techniques. Replication of study fundings in larger VPT samples may be important for revealing the effects of other risk and resilience factors associated with PBP trajectories. Second, the PBP was assessed using parent-report measures due to the lack of consistent multi-informant or observational measures of PBP at every timepoint. We note that using parent-report and repeating measures over time reduces shared method variance and that the measures used to assess the PBP have good-to-excellent psychometric properties and are widely used across clinical and research settings. Finally, the demographic distribution of our sample was predominantly Black and socioeconomically disadvantaged families, groups who are disproportionally affected by preterm birth. However, other groups also at risk of preterm birth (*i.e.,* Native American and Latine families) were not represented, limiting the generalizability of our findings.

## Conclusions

The study advances current knowledge of VPT children’s socioemotional development by employing longitudinal latent modeling to characterize the development of the PBP from late infancy to middle childhood, and by identifying robust predictors of PBP risk via cross-validation permutation testing. Key study findings show that VPT children have early and sustained risk for the PBP compered to FT children, at both the group- and individual-level. This suggests that early and ongoing mental health intervention and support is needed in this at-risk group. Current study findings also inform the modifiable factors to be targeted as part of early preventative interventions and further suggest that addressing maternal psychosocial stress as early as the NICU stay, early infant cognitive delays, and investing in under-resourced neighborhoods should be priority areas that may be most effective in mitigating risk for the emergence of the PBP in VPT children.

## Funding Acknowledgements

This study was supported by The National Institutes of Health (R01-HD057098, R37-MH113570, K02-NS089852, UL1-TR000448, K23-MH105179, K01-MH122735, K00-MH135485, F30-HD119918), Intellectual and Developmental Disabilities Research Center at Washington University (P50-HD103525), Cerebral Palsy International Research Foundation, The Dana Foundation, The Child Neurology Foundation, and The Doris Duke Charitable Foundation. Sponsors played no role in study design; the collection, analysis, or interpretation of data; the writing of the report; and/or the decision to submit the paper for publication.

## Data Availability

Data can be made available to qualified researchers by written request to Drs. C.D. Smyser and C.E. Rogers under the guidance of a formal data sharing agreement. Per NIH funding requirements, data related to the larger study will be shared on the open access NIMH Data Archive repository and made publicly available at the conclusion of the larger study.

## REFERENCES

1. Okwori G. Prevalence and correlates of mental health disorders among children & adolescents in U.S. Children and Youth Services Review. 2022;136:106441. doi:10.1016/j.childyouth.2022.106441

2. Yates R, Treyvaud K, Doyle LW, et al. Rates and Stability of Mental Health Disorders in Children Born Very Preterm at 7 and 13 Years. Pediatrics. 2020;145(5):e20192699. doi:10.1542/peds.2019-2699

3. Larsen J, Holland J, Kochhar P, et al. Comparing the Prevalence of Psychiatric Disorders in Cohorts of Children Born Extremely Preterm in 1995 and 2006: The EPICure Studies. JAACAP Open. Published online March 26, 2024. doi:10.1016/j.jaacop.2024.02.005

4. Samara M, Marlow N, Wolke D. Pervasive Behavior Problems at 6 Years of Age in a Total-Population Sample of Children Born at ≤25 Weeks of Gestation. Pediatrics. 2008;122(3):562–573. doi:10.1542/peds.2007-3231

5. Rogers CE, Sylvester CM, Mintz C, et al. Neonatal Amygdala Functional Connectivity at Rest in Healthy and Preterm Infants and Early Internalizing Symptoms. Journal of the American Academy of Child & Adolescent Psychiatry. 2017;56(2):157–166. doi:10.1016/j.jaac.2016.11.005

6. Thompson DK, Adamson C, Roberts G, et al. Hippocampal shape variations at term equivalent age in very preterm infants compared with term controls: Perinatal predictors and functional significance at age 7. NeuroImage. 2013;70:278–287. doi:10.1016/j.neuroimage.2012.12.053

7. Boardman JP, Counsell SJ. Invited Review: Factors associated with atypical brain development in preterm infants: insights from magnetic resonance imaging. Neuropathology and Applied Neurobiology. 2020;46(5):413–421. doi:10.1111/nan.12589

8. Cong X, Wu J, Vittner D, et al. The impact of cumulative pain/stress on neurobehavioral development of preterm infants in the NICU. Early Human Development. 2017;108:9–16. doi:10.1016/j.earlhumdev.2017.03.003

9. Montagna A, Nosarti C. Socio-Emotional Development Following Very Preterm Birth: Pathways to Psychopathology. Front Psychol. 2016;7. doi:10.3389/fpsyg.2016.00080

10. Woodward LJ, Lu Z, Morris AR, Healey DM. Preschool self regulation predicts later mental health and educational achievement in very preterm and typically developing children. The Clinical Neuropsychologist. 2017;31(2):404–422. doi:10.1080/13854046.2016.1251614

11. Johnson S, Marlow N. Preterm birth and childhood psychiatric disorders. Pediatr Res. 2011;69(5 Pt 2):11R–8R. doi:10.1203/PDR.0b013e318212faa0

12. Johnson S, Hollis C, Kochhar P, Hennessy E, Wolke D, Marlow N. Psychiatric disorders in extremely preterm children: longitudinal finding at age 11 years in the EPICure study. J Am Acad Child Adolesc Psychiatry. 2010;49(5):453–463.e1.

13. Anderson PJ, Miranda DM de, Albuquerque MR, et al. Psychiatric disorders in individuals born very preterm / very low-birth weight: An individual participant data (IPD) meta-analysis. eClinicalMedicine. 2021;42. doi:10.1016/j.eclinm.2021.101216

14. Fitzallen GC, Taylor HG, Bora S. What Do We Know About the Preterm Behavioral Phenotype? A Narrative Review. Front Psychiatry. 2020;11. doi:10.3389/fpsyt.2020.00154

15. Fitzallen GC, Griffin A, Taylor HG, Kirby JN, Liley HG, Bora S. Risk profiles of the preterm behavioral phenotype in children aged 3 to 18 years. Frontiers in Pediatrics. 2023;11. doi:10.3389/fped.2023.1084970

16. Burnett AC, Youssef G, Anderson PJ, et al. Exploring the “Preterm Behavioral Phenotype” in Children Born Extremely Preterm. Journal of Developmental & Behavioral Pediatrics. 2019;40(3):200. doi:10.1097/DBP.0000000000000646

17. Camerota M, Castellanos FX, Carter BS, et al. Trajectories of attention problems in preschoolers born very preterm. Child Psychology Psychiatry. 2025;66(5):667–676. doi:10.1111/jcpp.14074

18. Scott A, Winchester SB, Sullivan MC. Trajectories of problem behaviors from 4 to 23 years in former preterm infants. International Journal of Behavioral Development. 2018;42(2):237–247. doi:10.1177/0165025417692899

19. Zhou Y, Bartmann P, Tsalacopoulos N, Wolke D. Developmental trajectories of internalizing problems among individuals born very preterm/very low birthweight: early risk and resilience factors. Eur Child Adolesc Psychiatry. 2025;34(10):3197–3208. doi:10.1007/s00787-025-02736-3

20. McFayden TC, Harrop C, Roell KR, et al. Developmental Trajectories of Autistic Social Traits in Youth Born Extremely Preterm. Journal of the American Academy of Child & Adolescent Psychiatry. Published online December 2025:S0890856725022038. doi:10.1016/j.jaac.2025.11.016

21. Samuelsson M, Holsti A, Adamsson M, Serenius F, Hägglöf B, Farooqi A. Behavioral Patterns in Adolescents Born at 23 to 25 Weeks of Gestation. Pediatrics. Published online June 22, 2017:e20170199. doi:10.1542/peds.2017-0199

22. Tang T, Moerkerke M, Daniels N, et al. Pinpointing the Preterm Behavioural Phenotype in School-Aged Children Without Major Impairments: A Multi-Informant Approach Combining the Perspectives of Child, Parent and Clinician. J Autism Dev Disord. Published online December 29, 2025. doi:10.1007/s10803-025-07182-3

23. Lean RE, Lessov-Shlaggar C, Gerstein ED, et al. Maternal and Family Factors Differentiate Profiles of Psychiatric Impairments in Very Preterm Children at Age 5-Years. Journal of Child Psychology and Psychiatry. 2019;61(2):157–166. doi:10.1111/jcpp.13116

24. Liljenwall H, Lean RE, Smyser TA, Smyser CD, Rogers CE. Parental ADHD and ASD Symptoms and Contributions of Psychosocial Risk to Childhood ADHD and ASD Symptoms in Children Born Very Preterm. J Perinatol. 2023;43(4):458–464. doi:10.1038/s41372-022-01463-w

25. Njoroge WFM, Gerstein ED, Lean RE, Paul R, Smyser CD, Rogers CE. Neonatal Intensive Care Unit Latent Profiles of Maternal Distress: Associations With 5-Year Maternal and Child Mental Health Outcomes. Journal of the American Academy of Child & Adolescent Psychiatry. 2023;62(10):1123–1133. doi:10.1016/j.jaac.2023.02.015

26. Anaya B, Lean RE, Constantino-Pettit A, Smyser CD, Rogers CE. Trajectories of caregiver psychosocial stress and child psychiatric risk: The role of preterm birth and racial socioenvironmental inequity. Published online 2026.

27. Bishop CL, Lean RE, Smyser TA, Smyser CD, Rogers CE. Adverse Childhood Experiences and Socioemotional Outcomes of Children Born Very Preterm. The Journal of Pediatrics. 2025;276. doi:10.1016/j.jpeds.2024.114377

28. Gerstein ED, Woodman AC, Burnson C, Cheng ER, Poehlmann-Tynan J. Trajectories of Externalizing and Internalizing Behaviors in Preterm Children Admitted to a Neonatal Intensive Care Unit. The Journal of Pediatrics. 2017;187:111–118. doi:10.1016/j.jpeds.2017.04.047

29. Lawson GM, Hook CJ, Farah MJ. A meta-analysis of the relationship between socioeconomic status and executive function performance among children. Developmental Science. 2018;21(2):e12529. doi:10.1111/desc.12529

30. Lean RE, Gerstein ED, Smyser TA, Smyser CD, Rogers CE. Socioeconomic disadvantage and parental mood/affective problems links negative parenting and executive dysfunction in children born very preterm. Dev Psychopathol. 2023;35(3):1092–1107. doi:10.1017/S0954579421000961

31. Brenner RG, Smyser CD, Lean RE, et al. Microstructure of the Dorsal Anterior Cingulum Bundle in Very Preterm Neonates predicts the Preterm Behavioral Phenotype at 5 Years. Biological Psychiatry. 2021;89(5):433–440. doi:10.1016/j.biopsych.2020.06.015

32. Lean RE, Anaya B, Gorham L, Smyser CD, Rogers CE. Executive function and implications for the Preterm Behavioral Phenotype in very preterm children at age 9–10 years. J Neurodevelop Disord. Published online May 28, 2026. doi:10.1186/s11689-026-09710-3

33. Carter AS, Briggs-Gowan MJ, Jones SM, Little TD. The Infant-Toddler Social and Emotional Assessment (ITSEA): factor structure, reliability, and validity. J Abnorm Child Psychol. 2003;31(5):495–514.

34. Robins DL, Fein D, Barton ML, Green JA. The Modified Checklist for Autism in Toddlers: an initial study investigating the early detection of autism and pervasive developmental disorders. J Autism Dev Disord. 2001;31(2):131–144.

35. Achenbach TM, Rescorla LA. Manual for the ASEBA School-Age Forms & Profiles. University of Vermont, Research Center for Children, Youth, & Families; 2001.

36. Conners CK. Conners’ Rating Scales-Revised Technical Manual. Multi-Health Systems Inc.; 2000.

37. Constantino JN, Gruber CP. Social Responsiveness Scale, Second Edition (SRS-2). Western Psychological Services; 2012.

38. Birmaher B, Khrtarpal S, Brent D, et al. The Screen for Child Anxiety Related Emotional Disorders (SCARED): Scale Construction and Psychometric Characteristics. Journal of the American Academy of Child & Adolescent Psychiatry. 1997;36(4):545–553. doi:10.1097/00004583-199704000-00018

39. Conners C. Conners 3rd Edition. Multi-Health Systems Inc.; 2007.

40. Bölte S, Westerwald E, Holtmann M, Freitag C, Poustka F. Autistic Traits and Autism Spectrum Disorders: The Clinical Validity of Two Measures Presuming a Continuum of Social Communication Skills. J Autism Dev Disord. 2011;41(1):66–72. doi:10.1007/s10803-010-1024-9

41. Burgess A, Luke C, Jackman M, et al. Clinical utility and psychometric properties of tools for early detection of developmental concerns and disability in young children: A scoping review. Dev Med Child Neurol. 2025;67(3):286–306. doi:10.1111/dmcn.16076

42. Wakschlag LS, Tolan PH, Leventhal BL. “Ain’t Misbehavin”: Towards a Developmentally-Specified Nosology for Preschool Disruptive Behavior. J Child Psychol Psychiatry. 2010;51(1):3–22. doi:10.1111/j.1469-7610.2009.02184.x

43. Runyon K, Chesnut SR, Burley H. Screening for childhood anxiety: A meta-analysis of the screen for child anxiety related emotional disorders. J Affect Disord. 2018;240:220–229. doi:10.1016/j.jad.2018.07.049

44. Wieckowski AT, Williams LN, Rando J, Lyall K, Robins DL. Sensitivity and Specificity of the Modified Checklist for Autism in Toddlers (Original and Revised): A Systematic Review and Meta-analysis. JAMA Pediatr. 2023;177(4):373–383. doi:10.1001/jamapediatrics.2022.5975

45. Bayley N. Bayley Scales of Infant and Toddler Development, Third Edition (Bayley-III). Pearson Clinical; 2005.

46. Bode MM, D’Eugenio DB, Mettelman BB, Gross SJ. Predictive validity of the Bayley, Third Edition at 2 years for intelligence quotient at 4 years in preterm infants. J Dev Behav Pediatr. 2014;35(9):570–575. doi:10.1097/DBP.0000000000000110

47. Luttikhuizen dos Santos ES, de Kieviet JF, Königs M, van Elburg RM, Oosterlaan J. Predictive value of the Bayley Scales of Infant Development on development of very preterm/very low birth weight children: A meta-analysis. Early Human Development. 2013;89(7):487–496. doi:10.1016/j.earlhumdev.2013.03.008

48. Lean RE, Paul RA, Smyser TA, Smyser CD, Rogers C. Social Adversity and Cognitive, Language, and Motor Development of Very Preterm Children from 2 to 5 Years of Age. The Journal of Pediatrics. 2018;In Press.

49. Greene MM, Patra K, Nelson MN, Silvestri JM. Evaluating preterm infants with the Bayley-III: Patterns and correlates of development. Research in Developmental Disabilities. 2012;33(6):1948–1956. doi:10.1016/j.ridd.2012.05.024

50. Sansavini A, Pentimonti J, Justice L, et al. Language, motor and cognitive development of extremely preterm children: Modeling individual growth trajectories over the first three years of life. Journal of Communication Disorders. 2014;49:55–68. doi:10.1016/j.jcomdis.2014.02.005

51. Stein RE, Jessop DJ. Tables documenting the psychometric properties of a measure of the impact on chronic illness on a family. Published online 1985.

52. Stein REK, Riessman CK. The Development of an Impact-on-Family Scale: Preliminary Findings. Medical Care. 1980;18(4):465–472.

53. Treyvaud K, Doyle LW, Lee KJ, et al. Family functioning, burden and parenting stress 2 years after very preterm birth. Early Human Development. 2011;87(6):427–431. doi:10.1016/j.earlhumdev.2011.03.008

54. Hack M, Taylor HG, Klein N, Eiben R, Schatschneider C, Mercuri-Minich N. School-Age Outcomes in Children with Birth Weights under 750 g. New England Journal of Medicine. 1994;331(12):753–759. doi:10.1056/NEJM199409223311201

55. Mangin KS, Horwood LJ, Woodward LJ. Cognitive Development Trajectories of Very Preterm and Typically Developing Children. Child Dev. 2016;88(1):282–298. doi:10.1111/cdev.12585

56. Manley BJ, Roberts RS, Doyle LW, et al. Social Variables Predict Gains in Cognitive Scores across the Preschool Years in Children with Birth Weights 500 to 1250 Grams. The Journal of Pediatrics. 2015;166(4):870–876.e2. doi:10.1016/j.jpeds.2014.12.016

57. Kind AJH, Buckingham WR. Making Neighborhood-Disadvantage Metrics Accessible - The Neighborhood Atlas. N Engl J Med. 2018;378(26):2456–2458. doi:10.1056/NEJMp1802313

58. Beck AT, Steer RA, Brown GK. Manual for the Beck Depression Inventory-II. Psychological Corporation; 1996.

59. Zigmond AS, Snaith RP. The Hospital Anxiety and Depression Scale. Acta Psychiatica Scandinavica. Published online 1983. doi:10.1111/j.1600-0447.1983.tb09716.x

60. Stern AF. The Hospital Anxiety and Depression Scale. Occupational Medicine. 2014;64(5):393–394. doi:10.1093/occmed/kqu024

61. Sarason IG, Levine HM, Basham RB, Sarason BR. Assessing social support: The Social Support Questionnaire. Journal of Personality and Social Psychology. 1983;44(1):127–139. doi:10.1037/0022-3514.44.1.127

62. Abidin RR. Parenting Stress Index (PSI). Pediatric Psychology Stress; 1990.

63. Epstein NB, Baldwin LM, Bishop D. The McMaster family assessment device. Journal of Marital and Family Therapy. 1983;9(2):171–180.

64. Ridenour TA, Daley JG, Reich W. Factor analyses of the family assessment device. Fam Process. 1999;38(4):497–510.

65. Aarons GA, Mcdonald EJ, Connelly CD, Newton RR. Assessment of Family Functioning in Caucasian and Hispanic Americans: Reliability, Validity, and Factor Structure of the Family Assessment Device. Family Process. 2007;46(4):557–569. doi:10.1111/j.1545-5300.2007.00232.x

66. Belsky J, Crnic K, Gable S. The determinants of coparenting in families with toddler boys: spousal differences and daily hassles. Child Dev. 1995;66(3):629–642.

67. NICHD Early Child Care Research Network. Child care and mother-child interaction in the first 3 years of life. Dev Psychol. 1999;35(6):1399–1413.

68. Ciciolla L, Crnic KA, West SG. Determinants of Change in Maternal Sensitivity: Contributions of Context, Temperament, and Developmental Risk. Parent Sci Pract. 2013;13(3):178–195. doi:10.1080/15295192.2013.756354

69. Gerstein ED, Njoroge W, Paul RA, Smyser CD, Rogers CE. Maternal Depression and Stress in the NICU: Associations with Mother-Child Interactions at Age 5 Years. Journal of the American Academy of Child & Adolescent Psychiatry. 2019;58(3):350–358. doi:10.1016/j.jaac.2018.08.016

70. Carter AS, Briggs-Gowan MJ. Child Life Events Screener. Yale University; 1998.

71. Cyr PEP, Lean RE, Kenley JK, et al. Neonatal motor functional connectivity and motor outcomes at age two years in very preterm children with and without high-grade brain injury. Neuroimage Clin. 2022;36:103260. doi:10.1016/j.nicl.2022.103260

72. Lean RE, Han RH, Smyser TA, et al. Altered neonatal white and gray matter microstructure is associated with neurodevelopmental impairments in very preterm infants with high-grade brain injury. Pediatr Res. 2019;86(3):365–374. doi:10.1038/s41390-019-0461-1

73. Miles MS, Funk SG, Carlson J. Parental Stressor Scale: neonatal intensive care unit. Nurs Res. 1993;42(3):148–152.

74. Woodward LJ, Bora S, Clark CAC, et al. Very Preterm Birth: Maternal Experiences of the Neonatal Intensive Care Unit. J Perinatol. 2014;34(7):555–561. doi:10.1038/jp.2014.43

75. Lean RE, Lessov-Shlaggar CN, Gerstein ED, et al. Maternal and family factors differentiate profiles of psychiatric impairments in very preterm children at age 5-years. Journal of Child Psychology and Psychiatry. 2020;61(2):157–166. doi:10.1111/jcpp.13116

76. Ramphal B, Whalen DJ, Kenley JK, et al. Brain Connectivity and Socioeconomic Status at Birth and Externalizing Symptoms at Age 2 Years. Developmental Cognitive Neuroscience. Published online June 30, 2020:100811. doi:10.1016/j.dcn.2020.100811

77. Bland JM, Altman DG. Comparisons against baseline within randomised groups are often used and can be highly misleading. Trials. 2011;12:264. doi:10.1186/1745-6215-12-264

78. Rogers CE, Lenze SN, Luby JL. Late preterm birth, maternal depression, and risk of preschool psychiatric disorders. J Am Acad Child Adolesc Psychiatry. 2013;52(3):309–318. doi:10.1016/j.jaac.2012.12.005

79. Lipscomb ST, Leve LD, Harold GT, et al. Trajectories of parenting and child negative emotionality during infancy and toddlerhood: a longitudinal analysis. Child Dev. 2011;82(5):1661–1675. doi:10.1111/j.1467-8624.2011.01639.x

80. Olson SL, Choe DE, Sameroff AJ. Trajectories of child externalizing problems between ages 3 and 10 years: Contributions of children’s early effortful control, theory of mind, and parenting experiences. Dev Psychopathol. 2017;29(4):1333–1351. doi:10.1017/S095457941700030X

81. Kühl E, Geeraerts SB, Deković M, et al. Trajectories of Executive Functions and ADHD Symptoms in Preschoolers and the Role of Negative Parental Discipline. Developmental Neuropsychology. 2021;46(8):555–573. doi:10.1080/87565641.2021.1995736

82. Woodward LJ, Moor S, Hood KM, et al. Very preterm children show impairments across multiple neurodevelopmental domains by age 4 years. Arch Dis Child Fetal Neonatal Ed. 2009;94(5):F339–344. doi:10.1136/adc.2008.146282

83. Peverill M, Dirks MA, Narvaja T, Herts KL, Comer JS, McLaughlin KA. Socioeconomic status and child psychopathology in the United States: A meta-analysis of population-based studies. Clinical Psychology Review. 2021;83:101933. doi:10.1016/j.cpr.2020.101933

84. LeMoult J, Humphreys KL, Tracy A, Hoffmeister JA, Ip E, Gotlib IH. Meta-analysis: Exposure to Early Life Stress and Risk for Depression in Childhood and Adolescence. Journal of the American Academy of Child & Adolescent Psychiatry. 2020;59(7):842–855. doi:10.1016/j.jaac.2019.10.011

85. Koutra K, Mouatsou C, Margetaki K, Mavroeides G, Kampouri M, Chatzi L. From Early Stress to Adolescent Struggles: How Maternal Parenting Stress Shapes the Trajectories of Internalizing, Externalizing, and ADHD Symptoms. Pediatric Reports. 2025;17(4):76. doi:10.3390/pediatric17040076

86. Lee H, Fosco GM, Feinberg ME. Family functioning and child internalizing and externalizing problems: A 16-wave longitudinal study during the COVID-19 pandemic. Child Dev. 2025;96(1):426–440. doi:10.1111/cdev.14179

87. Pei F. The effects of two types of neighborhood factors on trajectory of internalizing and externalizing symptoms from early childhood to adolescence. PLoS One. 2024;19(6):e0305632. doi:10.1371/journal.pone.0305632

88. Goodman SH, Rouse MH, Connell AM, Broth MR, Hall CM, Heyward D. Maternal depression and child psychopathology: a meta-analytic review. Clin Child Fam Psychol Rev. 2011;14(1):1–27. doi:10.1007/s10567-010-0080-1

89. Gunnar M, Quevedo K. The neurobiology of stress and development. Annu Rev Psychol. 2007;58:145–173. doi:10.1146/annurev.psych.58.110405.085605

90. Humphreys KL, King LS, Sacchet MD, et al. Evidence for a Sensitive Period in the Effects of Early Life Stress on Hippocampal Volume. Dev Sci. 2019;22(3):e12775. doi:10.1111/desc.12775

91. Luby JL, Belden A, Harms MP, Tillman R, Barch DM. Preschool is a sensitive period for the influence of maternal support on the trajectory of hippocampal development. Proceedings of the National Academy of Sciences. 2016;113(20):5742–5747. doi:10.1073/pnas.1601443113

92. Luby JL, Barch DM, Whalen D, Tillman R, Freedland KE. A Randomized Controlled Trial of Parent-Child Psychotherapy Targeting Emotion Development for Early Childhood Depression. AJP. 2018;175(11):1102–1110. doi:10.1176/appi.ajp.2018.18030321

93. Treyvaud K. Parent and family outcomes following very preterm or very low birth weight birth: A review. Seminars in Fetal and Neonatal Medicine. 2014;19(2):131–135. doi:10.1016/j.siny.2013.10.008

94. Anaya B, Lean RE, Constantino-Pettit A, Smyser CD, Rogers CE. Trajectories of Caregiver Psychosocial Stress and Child Psychiatric Risk: The Role of Preterm Birth and Racial Socioenvironmental Inequity. Dev Psychobiol. 2026;68(5):e70198. doi:10.1002/dev.70198

95. Evans GW, Li D, Whipple SS. Cumulative risk and child development. Psychological Bulletin. 2013;139(6):1342–1396. doi:10.1037/a0031808

96. Blair C, Raver CC. Poverty, Stress, and Brain Development: New Directions for Prevention and Intervention. Academic Pediatrics. 2016;16(3, Supplement):S30–S36. doi:10.1016/j.acap.2016.01.010

97. Jami ES, Eilertsen EM, Hammerschlag AR, et al. Maternal and paternal effects on offspring internalizing problems: Results from genetic and family-based analyses. Am J Med Genet B Neuropsychiatr Genet. 2020;183(5):258–267. doi:10.1002/ajmg.b.32784

98. Hudson JL, Minihan S, Chen W, et al. Interventions for Young Children’s Mental Health: A Review of Reviews. Clin Child Fam Psychol Rev. 2023;26(3):593–641. doi:10.1007/s10567-023-00443-6

99. Steenwegen J, de Maat D, Lucassen N, et al. The Neighborhood Resources that Shape Children’s Well-Being: A Systematic Literature Review. Child Ind Res. 2026;19(4):1975–2013. doi:10.1007/s12187-026-10362-x

100. Woodward LJ, Anderson PJ, Austin NC, Howard K, Inder TE. Neonatal MRI to Predict Neurodevelopmental Outcomes in Preterm Infants. New England Journal of Medicine. 2006;355(7):685–694. doi:10.1056/NEJMoa053792

101. Jones KM, Champion PR, Woodward LJ. Social Competence of Preschool Children Born Very Preterm. Early Hum Dev. 2013;89(10):795–802. doi:10.1016/j.earlhumdev.2013.06.008

