## Supplemental Material for "Development of the Preterm Behavioral Phenotype Across Childhood"

**Funding Acknowledgements:** This study was supported by The National Institutes of Health (R01-HD057098, R37-MH113570, K02-NS089852, UL1-TR000448, K23-MH105179, K01-MH122735, K00-MH135485, F30-HD119918), Intellectual and Developmental Disabilities Research Center at Washington University (P50-HD103525), Cerebral Palsy International Research Foundation, The Dana Foundation, The Child Neurology Foundation, and The Doris Duke Charitable Foundation. Sponsors played no role in study design; the collection, analysis, or interpretation of data; the writing of the report; and/or the decision to submit the paper for publication.

**Conflicts of Interest:** None to disclose.

**Data Availability:** Data can be made available to qualified researchers by written request to Drs. C.D. Smyser and C.E. Rogers under the guidance of a formal data sharing agreement. Per NIH funding requirements, data related to the larger study will be shared on the open access NIMH Data Archive repository and made publicly available at the conclusion of the larger study.

**Expanded Methods: Multiple Imputation and Estimation of the Preterm Behavioral Phenotype (PBP)**

***Missingness Analysis and Multiple Imputation***

As part of data cleaning, missingness analysis was performed to examine patterns of missingness on key independent and dependent variables as well as the associations between missingness and the PBP indicators and early risk and resilience factors. Missingness co-occurred more frequently across the 2-year PBP indicators (Figure S1A) and across the observed parenting measures and maternal psychosocial stress index at the 2-year follow-up (Figure S1B). Additionally, these co-occurring patterns of missingness were related to study wave and birth group (Figure S2). Specifically, the FT group was recruited via two mechanisms including a group recruited from the local communities of the VPT group at age 5 years. This type of missingness is known as a planned missingness pattern.

Based on this Missing At Random (MAR) pattern (*i.e.,* the probability of missing values depended on observed data), we conducted multiple imputation^1^ using Multiple Imputations by Chained Equations (MICE) via the *mice* package^2^ in R.^3^ We used random forest imputation^4^ to impute the Bayley-III Cognitive, Language, and Motor standard scores, better capturing collinearity between these predictors. All other variables were imputed using the *mice* default specifications which uses predictive mean matching for continuous variables. We specified imputation of 40 datasets (with 30 iterations and fixed random seeding to ensure reproducibility), in line with best-practice recommendations when large missingness (> 40%) is present.^5^ Auxiliary variables included infant clinical variables (*e.g.,* gestational age) and measures from the 5-year follow-up that were similar to the measures from the 2-year follow-up including child neurodevelopmental abilities (*e.g.,* cognition, language, and fine and gross motor ability), maternal psychosocial stress and sociodemographic stressor indices, area deprivation percentiles, parent-child interaction ratings (sensitivity, intrusiveness, dyadic pleasure, dyadic conflict), and family factors including family dysfunction and stressful/traumatic life events. These indicators of interest represented the first available data point for the subset of FT children recruited at age 5 years, thereby improving model estimation and satisfying MAR assumptions.^6^ Follow-up analyses (Confirmatory Factor Analysis [CFA] and growth models) were conducted on the imputed datasets, implementing pooling of parameter estimates.^7^

To validate key study findings that were estimated using multiple imputation, we also conducted sensitivity analyses using (i) full information maximum likelihood (FIML) for longitudinal Confirmatory Factor Analysis (CFA) and (ii) using restricted maximum likelihood (REML) in growth models examining the effects of risk and resilience factors on PBP trajectories. FIML and REML approaches use all available information to estimate the model parameters, making the models tolerant of missing data. Findings overall indicated a similar pattern of results with some modest differences in the FT group (Fig. S3A). Specifically, models using FIML-derived PBP factor scores identified significant PBP differences between VPT and FT groups at the 5-year (*t*(322) = -3.026, *p* = .003) and 9-10-year visits (*t*(322) = -2.042, *p* = .042), but not at the 2-year visit (*t*(322) = -1.523, *p* = .129). Visit-to-visit patterns were also largely similar, but the significant decrease in PBP symptoms from the 2- to the 5-year visit in the FT group was not significant (*t*(534) = 1.997, *p* = .114). Trajectories of FIML-derived PBP factor scores also showed high and stable trajectories for the VPT group (Fig. S3B). However, trajectories for the FT group were low and stable, rather than decreasing over time as in the multiple imputation models. Findings from the growth models evaluating risk and resilience predictors of PBP trajectories using REML were identical to the reported models using multiple imputation. Given the modest percent missingness and MAR missingness pattern, the CFA solution based on multiple imputation was selected for the main analyses.

***Longitudinal Confirmatory Factor Analysis***

For the main analyses, we specified a longitudinal confirmatory factor analysis (CFA) to estimate a single latent PBP factor at each study visit (age 2, 5, and 9-10 years) using the *lavaan* package^8^ in R. The underlying indicator variables included in the PBP factors are shown in Table S1 and descriptive statistics are shown in Table S2. Residual covariances were freely estimated across assessments within the internalizing, ADHD, and social communication-interaction problem symptom domains. Based on modification indices, covariance between the CBCL Internalizing T-scores and the SCARED total anxiety scores at age 9-10 years was freed. Finally, latent factor covariances were also freely estimated.

***Longitudinal Measurement Invariance***

Given the methodological importance of using developmentally appropriate measures at each age, different measures were used to assess PBP symptoms at some of the follow-up waves. For example, internalizing problems was assessed with the gold-standard ITSEA at age 2 years and the CBCL at ages 5 and 9-10 years. While these are reliable and valid for the age range of our cohort and tap similar underlying constructs, it was prudent to determine the extent to which *full measurement invariance* could or could not be established. As such, we undertook supplementary analyses to evaluate partial measurement invariance across indicators within a PBP domain. More specifically, we tested measurement invariance of the **internalizing indicators** (ITSEA Internalizing, and CBCL Internalizing at ages 5 and 9-10), the **ADHD indicators** (ITSEA Activity/Impulsivity, CPRS-R ADHD index, Conners’ 3 Hyperactivity/Impulsivity, Conners’ 3 Inattention), and the **social communication-interaction problem indicators** (M-CHAT at age 2, and SRS-2 at ages 5 and 9-10). These analyses were performed using best-practice guidelines that suggest either *strong* or *strict* invariance are sufficient to establish measurement invariance,^9^ and that partial measurement invariance may be expected when modeling developmental constructs assessed with different age-appropriate measures over time.

We first tested *weak* or *metric* partial invariance by constraining the loadings of the indicators identified above to be equal across time, while the rest of the indicators were free to vary (CFI: 0.797; RMSEA: 0.17; SRMR: 0.11). Compared to our configural model, the metric model did not significantly worsen the fit (*F*(4, 323.1) = 1.946, *p* = .10). Second, we tested *strong* or *scalar* partial invariance, in which across-time invariance constraints were added on the intercepts of the indicators identified above and to the intercepts of the latent PBP factors (CFI: 0.799; RMSEA: 0.16; SRMR: 0.11). This model constrain did not worsen model fit (*F*(8, 1100.7) = 1.491, *p* = .16). Together, these results suggest that the PBP indicators reported by the current study show strong partial measurement invariance within internalizing, ADHD, and social communication-interaction problem domains, which is sufficient to model the growth structure of PBP latent factors over time. The metric model (Figure S3) was retained for exporting individual factor scores to model individual growth in PBP symptoms in subsequent analyses.

**Supplementary Tables**

**Table S1.** *Summary of measures included in the Preterm Behavioral Phenotype at each follow-up wave.*

| **Follow-up wave** | **Preterm Behavioral Phenotype Domain** | | |
| --- | --- | --- | --- |
|  | **Internalizing** | **ADHD** | **Social-communication interaction/Autism** |
| **2** | - ITSEA internalizing | - ITSEA activity/impulsivity | - ITSEA social competency^c,d^ - M-CHAT total failed |
| **5** | - CBCL^a^ internalizing | - Conners’ Parent Rating Scale-Revised ADHD index | - SRS-2 total |
| **9-10** | - CBCL^b^ internalizing - SCARED total | - Conners’ 3 hyperactivity/impulsivity index - Conners’ 3 inattention index | - SRS-2 total |
| *Note.* ITSEA, Infant Toddler Socioemotional Assessment; CBCL, Child Behavior Checklist; M-CHAT, Modified Checklist for Autism in Toddlers; SRS-2, Social Responsiveness Scale-2  ^a^ CBCL 1.5/5 and 6/18 used at the 5 year follow-up.  ^b^ CBCL 6/18 used at the 9-10 year follow-up  ^c^ ITSEA social competency includes an attention subscale  ^d^ ITSEA social competency was reverse scored prior to computing the 2-year PBP score. Higher scores on all other measures indicate greater symptomology. | | | |

**Table S2.** *Descriptives of PBP Indicators.*

| **Follow-up Visit** | **Indicator** | ***M (SD)*** | ***Range (Min – Max)*** |
| --- | --- | --- | --- |
| **2 Year** | ITSEA Internalizing | 50.32 (8.65) | 27.00 - 80.00 |
|  | ITSEA activity/impulsivity | 0.92 (0.37) | 0.00 - 2.00 |
|  | ITSEA social competency (reversed) | -42.52 (13.42) | -71.00 - -5.00 |
|  | MCHAT total failed | 2.32 (2.74) | 0.00 - 18.00 |
| **5 Year** | CBCL Internalizing | 48.58 (11.60) | 29.00 - 86.00 |
|  | Conners’ Parent Rating Scale-Revised ADHD index | 56.89 (13.12) | 39.00 - 90.00 |
|  | SRS-2 Total | 55.44 (11.39) | 37.00 - 90.00 |
| **9-10 Year** | CBCL Internalizing | 48.70 (9.22) | 33.00 - 80.00 |
|  | SCARED Total | 12.11 (9.19) | 0.00 - 58.00 |
|  | Conners’ 3 Hyperactivity/ Impulsivity Index | 54.58 (12.42) | 39.00 - 90.00 |
|  | Conners’ 3 Inattention Index | 59.35 (14.79) | 39.00 - 90.00 |
|  | SRS-2 Total | 55.47 (11.42) | 37.00 - 90.00 |

Table S3. Cross-Validation Variable Importance Metrics Within the VPT Group.

| **Predictor** | **M Importance** | **SE** | **95% CI** |
| --- | --- | --- | --- |
| Main effects (Intercept) |  |  |  |
| NICU Stress | **0.070** | **0.011** | **[0.049, 0.091]** |
| Child Stressful/Traumatic Life Events | **0.070** | **0.021** | **[0.029, 0.110]** |
| Maternal Psychosocial Stress Index | **0.069** | **0.029** | **[0.012, 0.125]** |
| Family Dysfunction | **0.016** | **0.001** | **[0.014, 0.019]** |
| Area Deprivation Index | 0.001 | 0.006 | [-0.010, 0.012] |
| High-grade White Matter Injury | -0.003 | 0.003 | [-0.010, 0.003] |
| Maternal Sociodemographic Stressor Index | -0.004 | 0.015 | [-0.033, 0.026] |
| Infant Clinical Risk Index | -0.004 | 0.002 | [-0.007, -0.001] |
| Bayley-III Cognition | -0.005 | 0.004 | [-0.012, 0.002] |
| Impact on Family | -0.016 | 0.006 | [-0.027, -0.005] |
| Interaction (Slope) ^a^ |  |  |  |
| Age x NICU Stress | **0.026** | **0.008** | **[0.010, 0.042]** |
| Age x Maternal Psychosocial Stress Index | 0.021 | 0.025 | [-0.027, 0.070] |
| Age x Bayley-III Cognition | 0.008 | 0.008 | [-0.007, 0.023] |
| Age x Infant Clinical Risk Index | 0.006 | 0.008 | [-0.009, 0.021] |
| Age x Family Dysfunction | -0.002 | 0.001 | [-0.005, 0.001] |
| Age x Area Deprivation Index | -0.005 | 0.011 | [-0.026, 0.016] |
| Age x Impact on Family | -0.011 | 0.002 | [-0.016, -0.007] |
| *Note*. CI = confidence interval; M Importance = mean variable importance across cross-validation folds; SE = standard error.  ^a^ Interaction (Slope) models controlled for the main effects in the interaction term. Variables included in this model were (i) main effects that were significant in the main effects-only model and (ii) risk factors that were significant in the whole cohort analysis. | | | |

**Supplementary Figures**

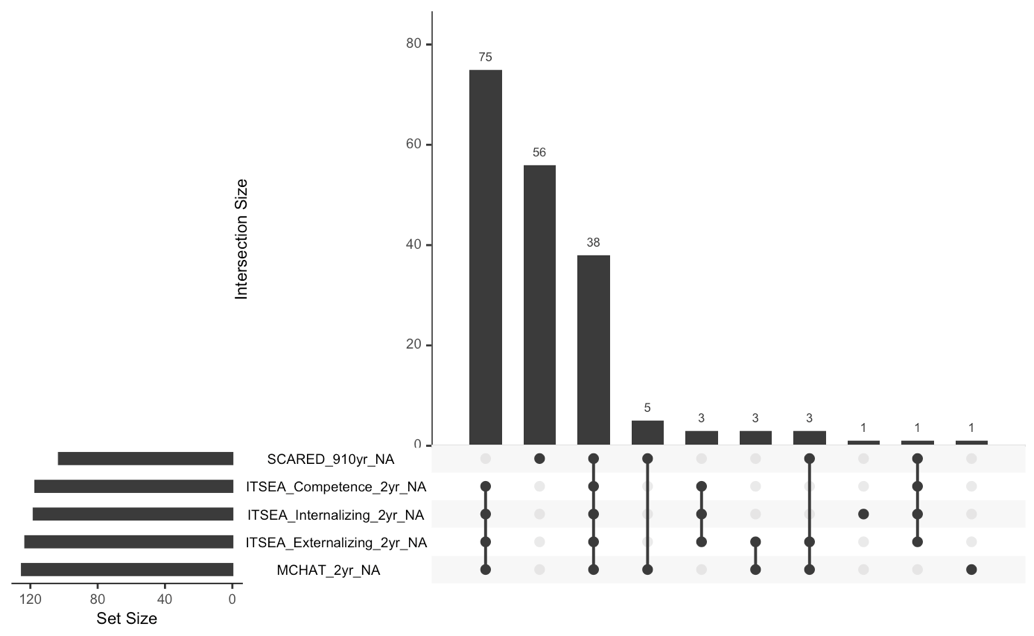

**B.**

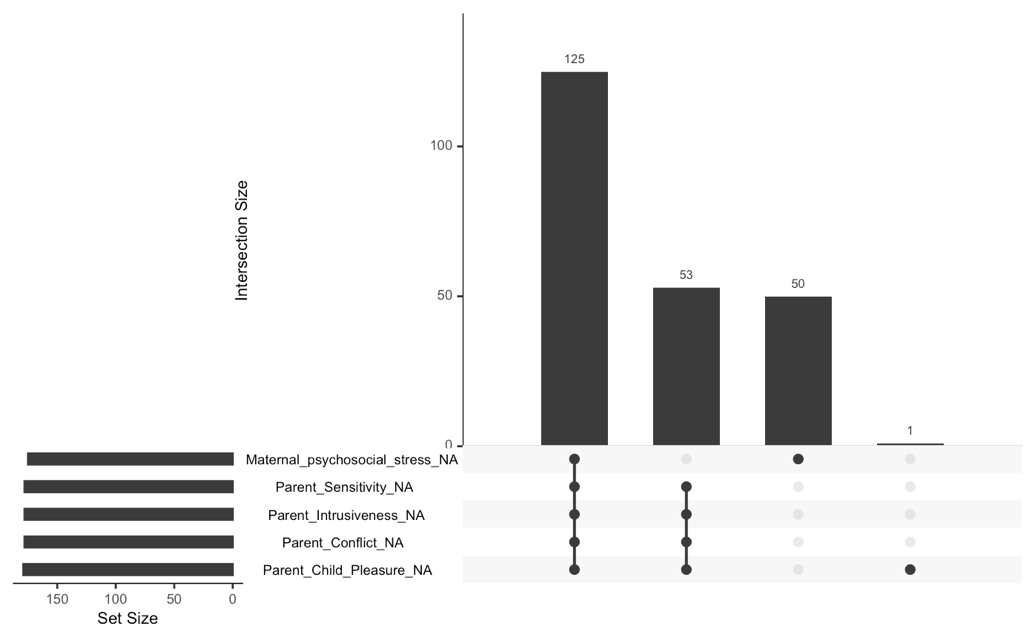

**Figure S1.** Interaction patterns in missingness across PBP indicators (A) and early risk and resilience factors (B).

**A.**

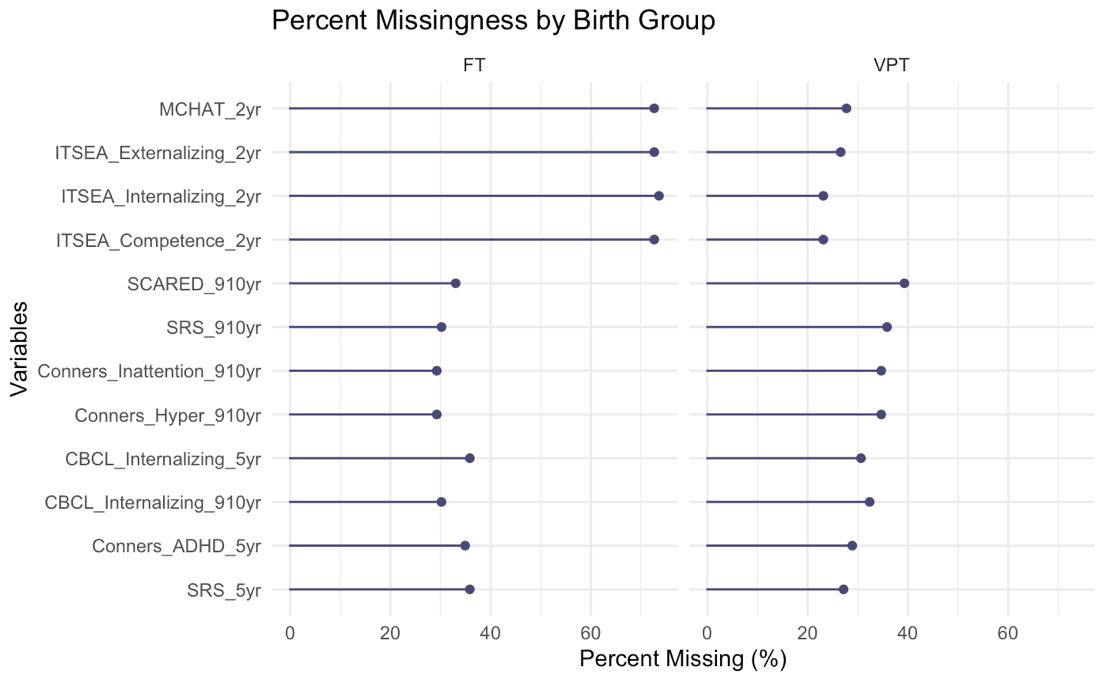

**B.**

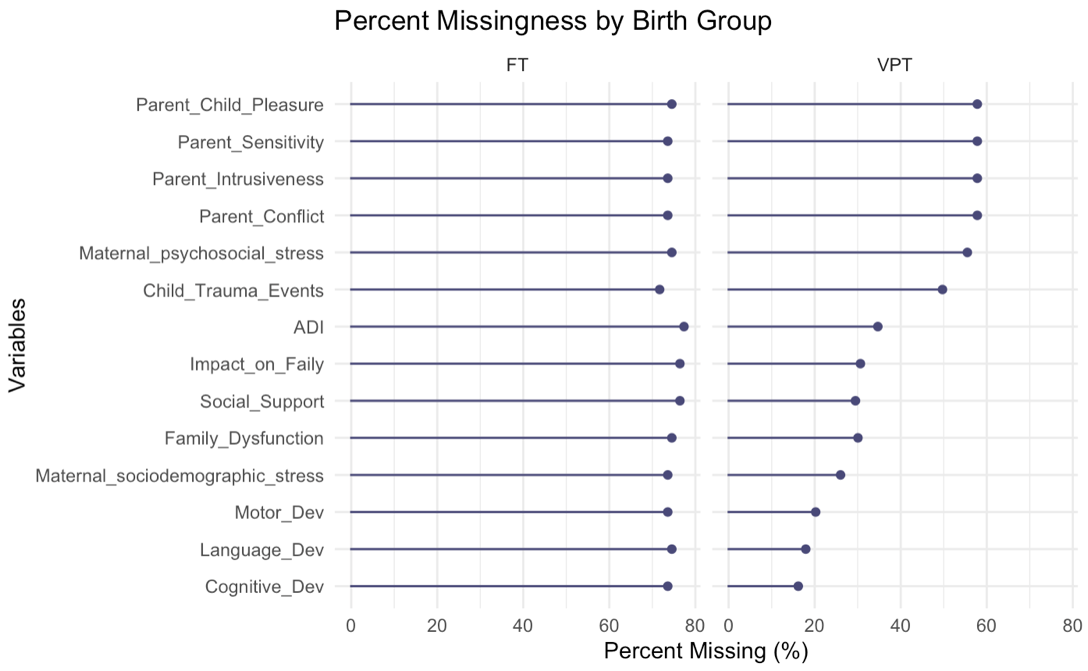

**Figure S2.** Percent missingness across PBP indicators (A) and early risk and resilience factors (B).

**A.**

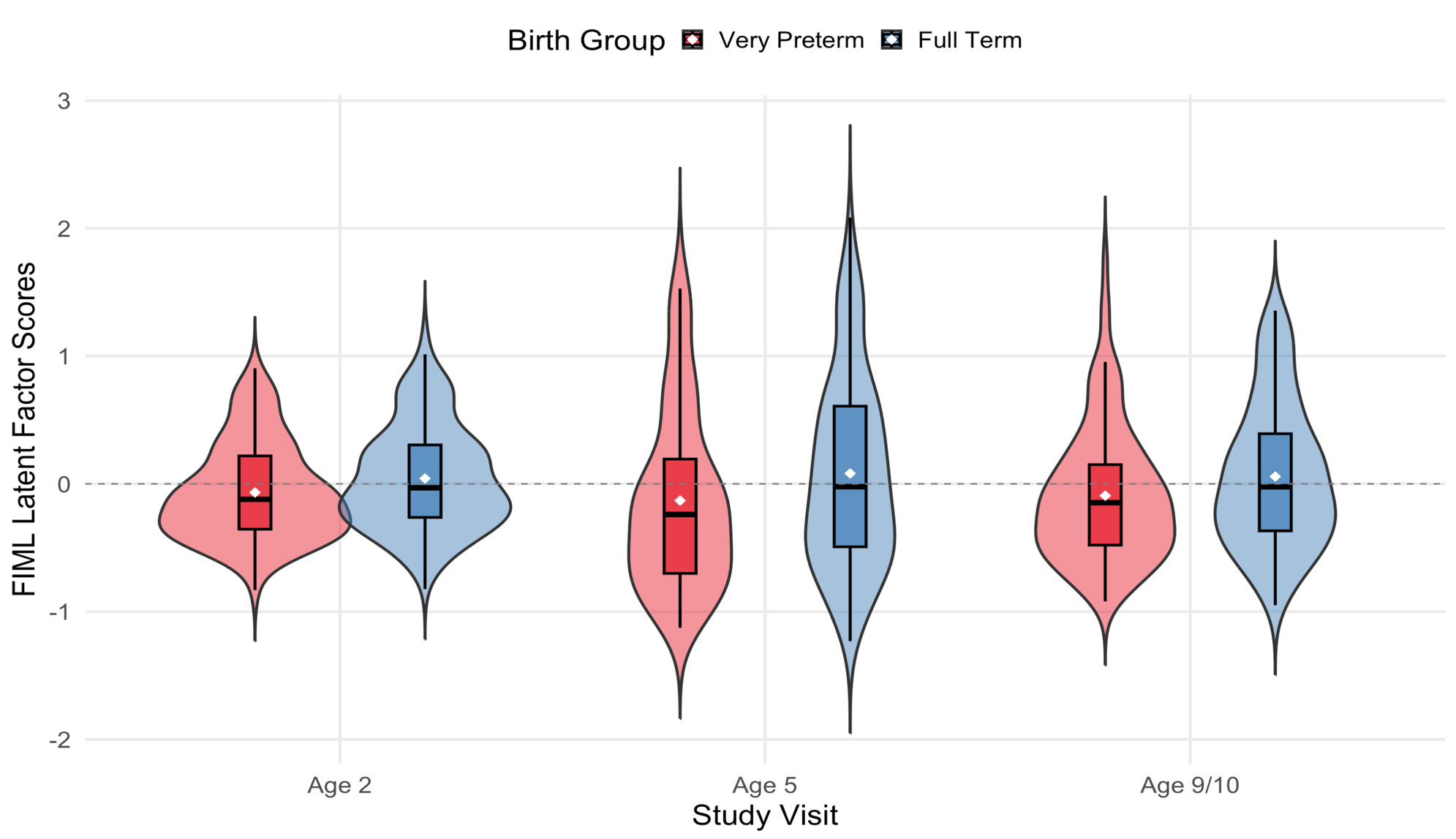

**B.**

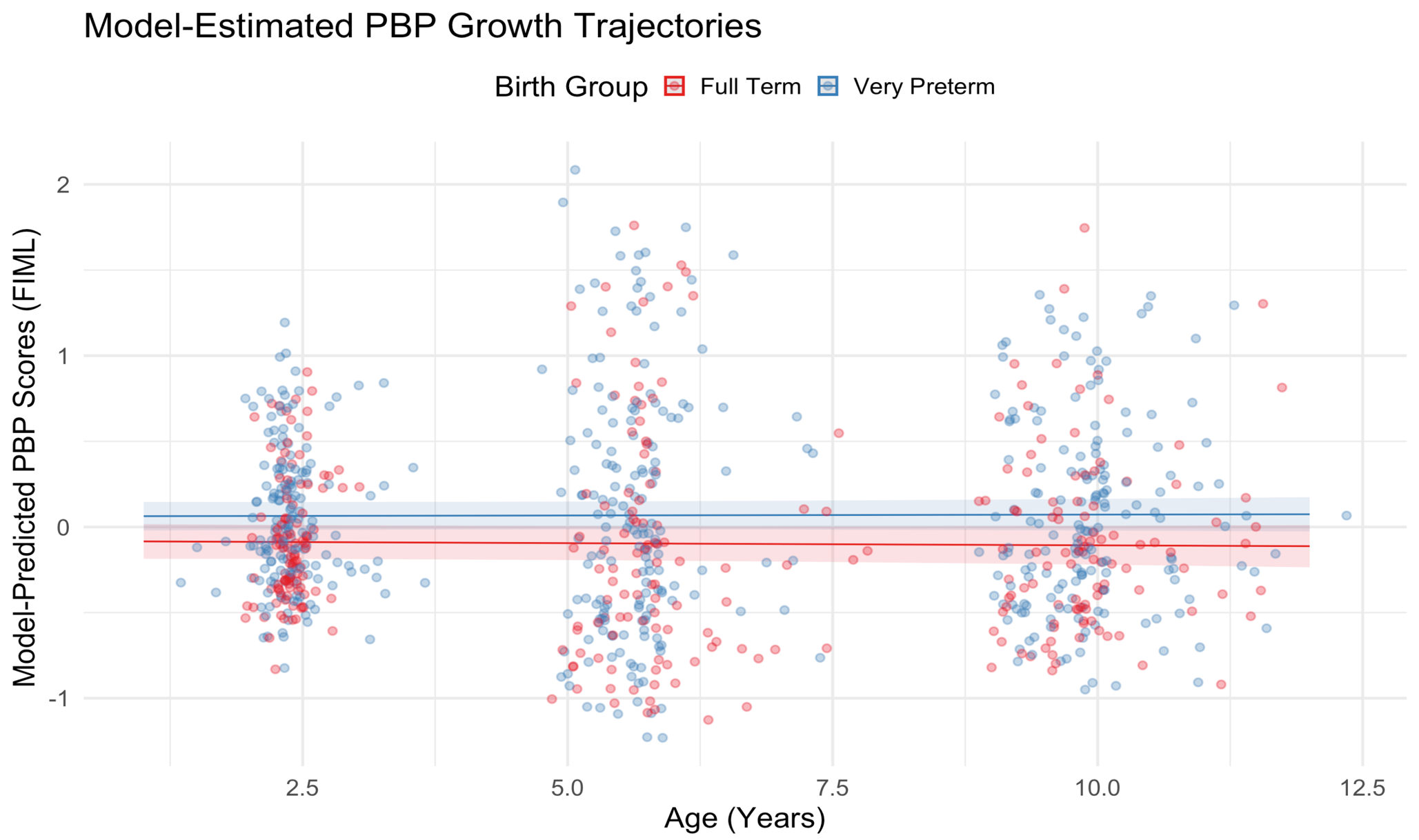

**Figure S3.** Age and birth group mean differences in PBP scores (Panel A) and model-estimated PBP individual trajectories between full term and very preterm groups (Panel B) from based confirmatory factor analysis (CFA) using full information maximum likelihood (FIML).

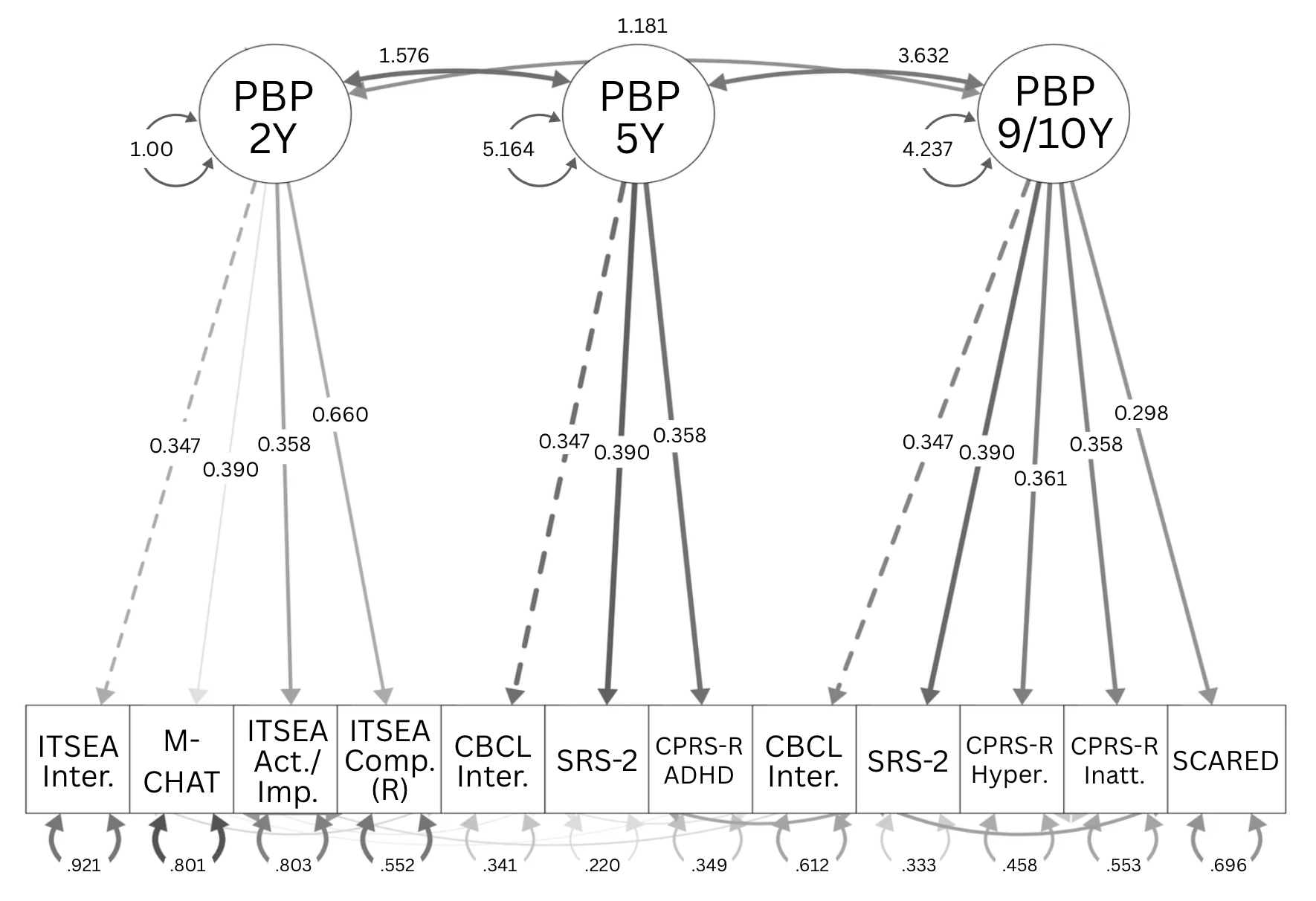

**Figure S4.** Longitudinal CFA of the Preterm Behavioral Phenotype (PBP) with metric invariance.

**References**

1.	Rubin DB. Inference and missing data. *Biometrika*. 1976;63(3):581-592. doi:10.1093/biomet/63.3.581

2.	Buuren S van, Groothuis-Oudshoorn K. mice: Multivariate Imputation by Chained Equations in R. *J Stat Softw*. 2011;45:1-67. doi:10.18637/jss.v045.i03

3.	R: The R Project for Statistical Computing. Accessed November 23, 2026. https://www.r-project.org/

4.	Doove LL, Van Buuren S, Dusseldorp E. Recursive partitioning for missing data imputation in the presence of interaction effects. *Comput Stat Data Anal*. 2014;72:92-104. doi:10.1016/j.csda.2013.10.025

5.	Jia F, Wu W. A comparison of multiple imputation strategies to deal with missing nonnormal data in structural equation modeling. *Behav Res Methods*. 2023;55(6):3100-3119. doi:10.3758/s13428-022-01936-y

6.	Azur MJ, Stuart EA, Frangakis C, Leaf PJ. Multiple imputation by chained equations: what is it and how does it work? *Int J Methods Psychiatr Res*. 2011;20(1):40-49. doi:10.1002/mpr.329

7.	Little RJA, Rubin DB. *Statistical Analysis with Missing Data*. John Wiley & Sons; 2019.

8.	Rosseel Y. lavaan: An R Package for Structural Equation Modeling. *J Stat Softw*. 2012;48:1-36. doi:10.18637/jss.v048.i02

9.	Ferrer E, Balluerka N, Widaman KF. Factorial Invariance and the Specification of Second-Order Latent Growth Models. *Methodology*. 2008;4(1):22-36. doi:10.1027/1614-2241.4.1.22
